# Costs of a treatment decision algorithm-based approach for paediatric tuberculosis in Mozambique and Zambia

**DOI:** 10.64898/2026.12.18.26370753

**Authors:** Chileshe Lesa, Jordão Nelmo Manjate, Khunga Morton, Nyashadzaishe Mafirakureva, Pedroso Nhassengo, Angel Mubanga, Benedita Jose, Chishala Chabala, Olivier Marcy, Celso Khosa, Peter J. Dodd, Marc d’Elbée, the Decide TB study group

**Author notes:** Corresponding autor.

## Abstract

**Background:** Treatment decision algorithms (TDA) have been conditionally recommended by the World Health Organization since 2022 for children <10 years with presumptive tuberculosis. Evidence on costs and cost-effectiveness of TDAs remains limited. We assessed costs of implementing a comprehensive TDA-based approach, including short-treatment regimen (STR) for children with non-severe tuberculosis, at decentralised healthcare levels in Mozambique and Zambia.

**Methods:** As part of the Decide-TB trial (NCT06593080), we collected data in 57 facilities delivering child TB services in 8 districts across both countries. Unit costs were estimated in 2026 US dollars using an ingredient-based costing methodology incorporating a time-and-motion study, and disaggregated by funding source.

**Results:** Across all healthcare levels, for Mozambique and Zambia respectively, cost per child treated for TB ranged between US$113.78-US$138.53 and US$121.39-US$153.15 in the standard-of care, US$119.09-US$142.93 and US$122.04-US$148.26 with TDAs, US$103.40-US$126.99 and US$107.02-US$132.21 with both TDAs and STR. Funding sources were largely external, accounting for 76%-90% of total cost per child treated for TB, driven by drug costs, followed by medical supplies.

**Conclusion:** Routine use of TDAs may not substantially increase cost per child treated for tuberculosis. Heavy reliance on external funding should be accounted for in financial planning to integrate TDAs in national scale-up strategies.

## INTRODUCTION

Tuberculosis (TB) remains a major global health problem. Children aged 0-14 years experienced approximately 1.2 million TB episodes in 2024, with a case fatality rate of 11.5%, and only an estimated 58% were notified globally.^1,2^ Diagnosis of TB in children is more challenging than in adults because childhood TB is often paucibacillary, and young children may have difficulty producing suitable respiratory specimens, resulting in low yield of microbiological tests.^3,4^ These challenges necessitate a comprehensive diagnostic approach integrating clinical, radiological, immunological, and microbiological evidence. Treatment Decision Algorithms (TDAs) provide a standardised, scoring-based approach to support TB diagnosis, particularly at lower healthcare levels where paediatric expertise may be limited. In 2022, the World Health Organisation (WHO) conditionally recommended the use of TDAs to improve pulmonary TB diagnosis in children.^2,3^ However, TDA implementation requires resources and training for clinical assessment, bacteriological testing, chest radiography and healthcare-worker time. In parallel, WHO-recommended 4-month Shorter Treatment Regimens (STR) (vs. standard 6-month regimen) for children with non-severe TB may help reduce treatment-related resource requirements.^5^

Economic evidence to support these developments in paediatric TB diagnosis and treatment remains limited. Previous studies have examined the cost-effectiveness of TDA-based approaches, including severe acute malnutrition strategies, and have also estimated the costs of implementing integrated TDA interventions through modelling approaches.^6,7^ However, there are few comprehensive cost-effectiveness analyses (CEAs) of integrated paediatric TB diagnostic and treatment approaches, in part due to limited availability of relevant cost data. Particularly, there is little empirical evidence on the primary costs of implementing a comprehensive TDA-based approach compared with usual care in routine programme settings.

Cost data is increasingly important as TB programmes operate under tightening health budgets and uncertain external financing. Decision-makers require evidence on whether interventions improve diagnostic and treatment outcomes, resources required, affordability, and distribution of costs across payers. However, paediatric TB costing studies disaggregating costs by payer are lacking. This limits governments’ and programme funders’ ability to assess budgetary implications of adopting new diagnostic strategies.

Mozambique and Zambia have a high TB burden, with estimated incidence rates of 361 and 283 per 100,000 population, respectively.^2^ The true TB incidence in children in both countries remains unknown, but children account for 6% and 12% of national TB notifications, respectively.^3,4^ We sought to estimate the implementation costs of a comprehensive TDA-based approach for paediatric tuberculosis versus standard of care (SOC) in Mozambique and Zambia in the context of a large programmatic pilot trial, and to estimate average unit costs of TB services (per outcome and per activity) in both SOC and the Decide-TB intervention. We aimed to provide cost evidence needed to strengthen future CEAs and inform resource allocation decisions for paediatric TB programmes in resource-constrained settings.

## METHODS

### 2.1. Setting and Decide-TB intervention

We conducted a costing study as part of the Decide-TB stepped-wedge cluster randomised trial in Mozambique and Zambia. The trial protocol is described elsewhere.^2^ Briefly, the trial was a hybrid effectiveness implementation trial assessing the effects of introducing a comprehensive TDA-based approach for childhood tuberculosis care at primary and secondary healthcare levels. National Tuberculosis Programs (NTPs) implemented the TDA-based intervention with support from scientific partners for key implementation strategies: training, clinical mentoring, support supervision, and digital tools. The trial covered eight districts (four per country), using district hospitals and six selected primary health centres as study clusters (**Table 1, Appendix Figure 1**).

**Table 1.**
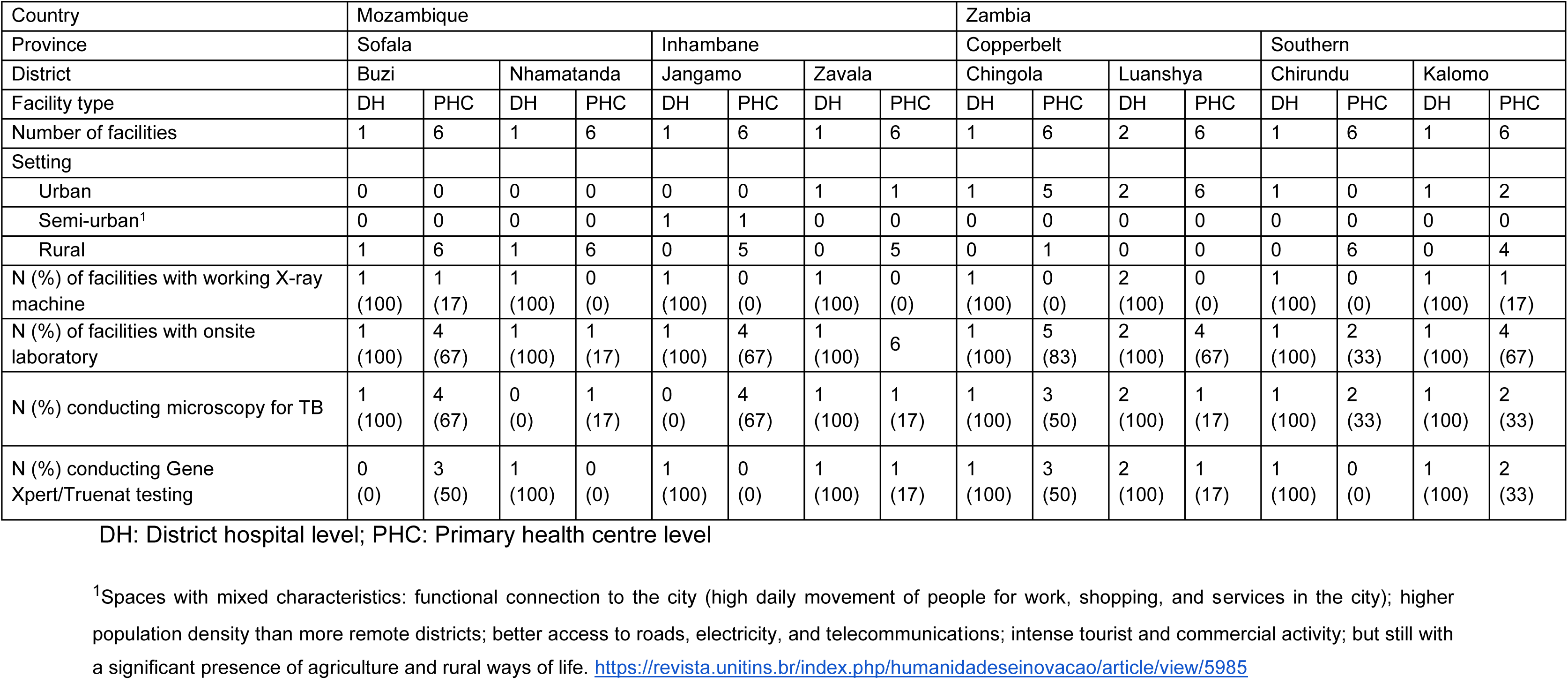
Sample overview and facility description.

All facilities were government-funded. The approach comprised the WHO-suggested TDA A (at District Hospital (DH) level or facilities with Chest X-ray (CXR)), TDA B (at Primary Health Centre (PHC) level or where CXR was not available) and PAANTHER TDA for Children Living with HIV (CLHIV) and TB-Speed Severe Acute Malnutrition (SAM) TDAs for children hospitalised with SAM, recommended for use at DH level. Within the intervention arm, tuberculosis disease severity was also assessed after TDA-based diagnosis to determine eligibility for either the short 4-month (STR) or standard 6-month regimen. TDAs were used on tablets through Clinical Decision Support System (CDSS) and Electronic Medical Records (EMR).

### 2.2. Cost data collection

We adapted cost data collection tools from the Value-TB project, following the WHO costing guidance.^8^ We sourced labour costs from national pay scales and Decide-TB project accounts, medication costs from the Stop TB Partnership catalogue,^9^ and consumables, staff training, mentoring/supervision activities, digital tool development and equipment from project accounts, while accounting for freight and supply chain costs. We adopted a provider’s perspective. Costs were disaggregated by funding source (government-funded and external). To value labour contribution, we conducted a time-motion study to estimate time spent on each patient care task under the SOC and the Decide-TB intervention using timesheets. Healthcare workers participated voluntarily and signed informed consent forms. Participants included doctors, clinical officers, nurses, laboratory technicians, and radiographers at DH and PHC levels. Radiology and laboratory activity data were collected from registers at health facilities during a retrospective 12-months SOC period (Mozambique: 21/12/2023 -20/12/2024; Zambia: 01/09/2023 - 31/08/2024), and following 11-12 months once the intervention was implemented in all districts (Mozambique and Zambia: 01/06/2025 - 31/05/2026).

A health economic analysis plan was developed jointly by economists, modellers, international and country investigators.^10^ The economic analyses were nested within the main study protocol.

### 2.3. Outcome data

Health facility-level data on outpatient visits and patients assessed and treated for tuberculosis were collected through the NTP for the retrospective one-year SOC period, whereas we used systematic screening for the Decide-TB intervention as per protocol. The Decide-TB trial effectiveness findings are not yet published. Because the diagnostic accuracy (sensitivity and specificity) of the TDA-based approach is not yet established, we assumed a constant presumptive TB rate. We applied hypothetical intervention effects based on five defined scenarios 0% (no effect; primary analysis), 5%, 10%, 15%, and 20% increase in tuberculosis case detection compared with the SOC. In Mozambique, only one DH (Buzi) reported tuberculosis patients; the three other DHs referred patients to nearby PHCs.

### 2.4. Cost data analysis

To inform financial planning, we estimated the cost per child treated for tuberculosis for the primary cost analysis, and the cost per child attending care as the secondary analysis, either including or excluding treatment costs. We estimated unit costs using ingredient-based costing, quantifying and summing resources per child to determine direct healthcare costs by age, HIV status, and care pathway (**Appendix Text 1**). Unit costs were estimated for each strategy: i) following national guidelines (SOC), ii) TDA-based intervention, iii) TDA-based intervention with STR. Costs were stratified by age, HIV status, care pathway, testing approach, and weight-based TB treatment regimens, following local guidelines. We assumed an equal proportion of children treated for TB in the age groups 0-4 versus 5-14 years old. We assumed life years of training, building, large and small equipment were 3, 30, 10 and 5 years, respectively.

Costs were estimated in 2026 US dollars (US$) using the annual Consumer Price Index from national statistics agencies. We used a discount rate of 3% for the annualisation of the economic equipment costs following guidelines.^8,11^ Economic data entry, cleaning and facility-level cost analysis were conducted in Microsoft Excel, and above facility-level analysis in R software (version 4.6.1). A one-way sensitivity analysis assessed key economic assumptions. We varied the discount rate, equipment life years, and equipment shipping, transportation and maintenance costs. We complied with the 2022 Consolidated Health Economic Evaluation Reporting Standards reporting guidelines (**Appendix Table 1**).^12^

### 2.5. Ethics

The Decide-TB trial (NCT06593080) received ethics approval from national ethics committees in Mozambique (Instituto Nacional de Saúde review board and National Committee for Bioethics in Health) and Zambia (University of Zambia Biomedical Research Ethics Committee and National Health Research Authority).^2^

## RESULTS

### 3.1. Tuberculosis outcome data and hypothetical impact scenarios

In the SOC period, averaged TB treatment rate per 1000 children attending care was higher in Mozambique and higher rates were observed at DH level (Mozambican DH and PHC: 1.5% and 0.8%, Zambian DH and PHC: 0.9% and 0.4%) (**Appendix Table 4)**. Compared to no impact (TB treatment rate in SOC), the highest modelled TDA intervention impact scenario (20% effect) led to TB treatment rates up to 1.8% at DH and 1% at PHC-level in Mozambique, and up to 1.1% at DH-level and 0.5% at PHC-level in Zambia.

### 3.2. Time and motion study results

Overall, reported times by healthcare workers (N=345) were mostly consistent between the SOC and intervention phases (**Appendix Table 2**). TB screening times were reportedly lower during the intervention compared to SOC. Mozambican HCWs consistently reported longer durations for most activities than Zambian HCWs. For new TB care activities, HCWs in Mozambique reported higher consultation times to provide a diagnosis using TDAs (14-22 minutes) compared to SOC (10 minutes), whereas Zambian HCWs reported lower consultation times with TDAs (10-13 minutes) compared to SOC (15 minutes).

### 3.3. Unit costs

For HIV-negative children aged 0-14 years at DH level in Mozambique, average cost (standard deviation) per child treated for TB was US$138.53 (9.64) in the SOC, increased to US$142.93 (12.18) under TDA, but decreased to US$126.99 (12.09) under TDA with STR (**Table 2**, **Figure 1**). Similar patterns of cost behaviour were observed at PHC level in both countries. We estimated slightly higher costs at DH level in Zambia in SOC (US$153.15 [5.91]), compared to TDA only (US$148.26 [6.06]) and TDA with STR (US$132.21 [5.89]), explained by the lower time reported by HCWs for conducting TB care activities in the time and motion study (**Appendix Table 2**). Across countries and healthcare levels, cost drivers per child TB treated were drug costs, followed by personnel, medical supplies and equipment costs (**Figure 1**). Incremental costs per child attending care remained fairly constant across all impact scenarios at both healthcare levels in Mozambique (US$0.65-US$0.75) and in Zambia (US$0.10-US$0.20) (**Figure 2**).

**Table 2.** Cost in USD per child treated for TB (including treatment costs) in the standard of care and the Decide-TB intervention by cost inputs, healthcare level and by country, assuming no effect of the Decide-TB intervention on TB detection rate.

|  | Mozambique |  |  |  |  |  | Zambia |  |  |  |  |  |
|  | SOC |  | TDA |  | TDA+STR |  | SOC |  | TDA |  | TDA+STR |  |
|  | DH | PHC | DH | PHC | DH | PHC | DH | PHC | DH | PHC | DH | PHC |
|  | Mean (SD) | Mean (SD) | Mean (SD) | Mean (SD) | Mean (SD) | Mean (SD) | Mean (SD) | Mean (SD) | Mean (SD) | Mean (SD) | Mean (SD) | Mean (SD) |
|---|---|---|---|---|---|---|---|---|---|---|---|---|
| Cost inputs |  |  |  |  |  |  |  |  |  |  |  |  |
| *Start-up* |  |  |  |  |  |  |  |  |  |  |  |  |
| Training | 0.06 (0.02) | 0.13 (0.15) | 0.20 (0.08) | 0.47 (0.28) | 0.20 (0.08) | 0.47 (0.28) | 0.08 (0.07) | 0.21 (0.30) | 0.17 (0.08) | 0.63 (1.08) | 0.17 (0.08) | 0.63 (1.08) |
| *Capital* |  |  |  |  |  |  |  |  |  |  |  |  |
| Buildings | 0.03 (0.02) | 0.01 (0.02) | 0.03 (0.02) | 0.01 (0.02) | 0.03 (0.02) | 0.01 (0.02) | 3.78 (1.94) | 0.68 (0.60) | 2.88 (0.95) | 0.94 (0.94) | 2.59 (0.90) | 0.80 (0.80) |
| Laboratory and Medical equipment | 8.88 (6.29) | 0.94 (2.31) | 9.43 (5.98) | 1.10 (2.26) | 9.43 (5.98) | 1.10 (2.26) | 10.59 (3.38) | 3.72 (5.24) | 9.69 (2.89) | 4.03 (5.22) | 9.64 (2.90) | 4.00 (5.23) |
| Non-medical equipment | 2.41 (0.95) | 0.57 (1.14) | 1.89 (1.25) | 1.31 (1.75) | 1.89 (1.25) | 1.31 (1.75) | 3.75 (1.92) | 1.66 (2.41) | 3.49 (2.09) | 2.38 (2.59) | 3.49 (2.09) | 2.38 (2.59) |
| Furniture | 0.27 (0.10) | 0.10 (0.12) | 0.23 (0.15) | 0.12 (0.17) | 0.23 (0.15) | 0.11 (0.17) | 0.48 (0.17) | 0.18 (0.20) | 0.43 (0.16) | 0.27 (0.40) | 0.38 (0.15) | 0.22 (0.30) |
| *Recurrent* |  |  |  |  |  |  |  |  |  |  |  |  |
| Staff | 14.89 (0.00) | 10.38 (2.13) | 18.86 (2.34) | 13.75 (2.90) | 16.79 (2.34) | 11.68 (2.90) | 12.23 (0.07) | 9.15 (2.01) | 8.32 (0.10) | 6.55 (1.11) | 7.13 (0.10) | 5.37 (1.11) |
| Medical supplies | 9.31 (0.23) | 1.50 (3.07) | 9.12 (0.68) | 1.59 (3.06) | 9.11 (0.68) | 1.58 (3.06) | 17.17 (1.14) | 4.68 (7.08) | 17.78 (1.32) | 5.33 (7.53) | 17.54 (1.31) | 5.29 (7.52) |
| Drugs | 98.80 (0.00) | 98.80 (0.00) | 98.80 (0.00) | 98.80 (0.00) | 85.22 (0.00) | 85.22 (0.00) | 98.80 (0.00) | 98.80 (0.00) | 98.80 (0.00) | 98.80 (0.00) | 85.22 (0.00) | 85.22 (0.00) |
| Other (non-medical) supplies | 0.13 (0.00) | 0.08 (0.02) | 0.13 (0.00) | 0.08 (0.02) | 0.13 (0.00) | 0.08 (0.02) | 0.44 (0.06) | 0.20 (0.07) | 0.41 (0.03) | 0.21 (0.07) | 0.37 (0.02) | 0.20 (0.07) |
| Capital maintenance | 1.74 (1.25) | 0.58 (0.73) | 1.97 (1.26) | 0.53 (0.60) | 1.70 (1.17) | 0.50 (0.60) | 2.00 (0.66) | 1.72 (0.86) | 1.97 (0.59) | 1.92 (0.82) | 1.35 (0.56) | 1.84 (0.82) |
| Utilities | 0.39 (0.39) | 0.13 (0.19) | 0.39 (0.39) | 0.13 (0.19) | 0.39 (0.39) | 0.13 (0.19) | 0.65 (0.32) | 0.16 (0.28) | 0.65 (0.32) | 0.16 (0.28) | 0.65 (0.32) | 0.16 (0.28) |
| Transport recurrent (incl. courier services) | - | 0.49 (0.11) | - | 0.49 (0.13) | - | 0.49 (0.13) | - | 0.90 (0.27) | - | 0.86 (0.24) | - | 0.86 (0.24) |
| Other recurrent (mentoring & supervision) | - | - | 0.14 (0.09) | 0.34 (0.26) | 0.14 (0.09) | 0.34 (0.26) | - | - | 0.12 (0.09) | 0.41 (0.75) | 0.12 (0.09) | 0.41 (0.75) |
| Other Shared and Overhead Costs | 1.63 (1.45) | 0.49 (0.56) | 1.73 (1.46) | 0.76 (0.81) | 1.73 (1.46) | 0.76 (0.81) | 3.17 (0.95) | 0.57 (1.54) | 3.55 (1.26) | 0.95 (1.64) | 3.55 (1.26) | 0.99 (1.62) |
| **Total cost per child treated for TB** | **138.53 (9.64)** | **113.73 (8.28)** | **142.93 (12.18)** | **119.09 (9.03)** | **126.99 (12.09)** | **103.40 (9.01)** | **153.15 (5.91)** | **121.39 (17.09)** | **148.26 (6.06)** | **122.04 (15.72)** | **132.21 (5.89)** | **107.02 (15.69)** |
| *Outcome* |  |  |  |  |  |  |  |  |  |  |  |  |
| Number of children attending care | 38,093 | 294,655 | 38,093 | 294,655 | 38,093 | 294,655 | 42,680 | 194,168 | 42,680 | 194,168 | 42,680 | 194,168 |
| Number of children with presumptive TB | 152 | 1179 | 152 | 1179 | 152 | 1179 | 427 | 1942 | 427 | 1942 | 427 | 1942 |
| Number of children initiated on TB treatment | 57 | 242 | 57 | 242 | 57 | 242 | 39 | 84 | 39 | 84 | 39 | 84 |
| TB treatment rate (per 1000 children attending care) | 1.5% | 0.8% | 1.5% | 0.8% | 1.5% | 0.8% | 0.9% | 0.4% | 0.9% | 0.4% | 0.9% | 0.4% |
| *Unit costs* |  |  |  |  |  |  |  |  |  |  |  |  |
| **Cost per child attending care** | **0.34 (0.14)** | **0.34 (0.22)** | **1.03 (0.14)** | **1.05 (0.22)** | **1.02 (0.12)** | **1.04 (0.20)** | **0.37 (0.25)** | **0.21 (0.09)** | **0.51 (0.27)** | **0.38 (0.11)** | **0.49 (0.25)** | **0.38 (0.10)** |

SOC: Standard-of-care; TDA: Treatment decision algorithm-based approach; TDA + STR: Treatment decision algorithm-based approach and shorter tuberculosis treatment regimen; DH: District hospital level; PHC: Primary health centre level; SD: Standard deviation; TB: Tuberculosis.

**Figure 1.**
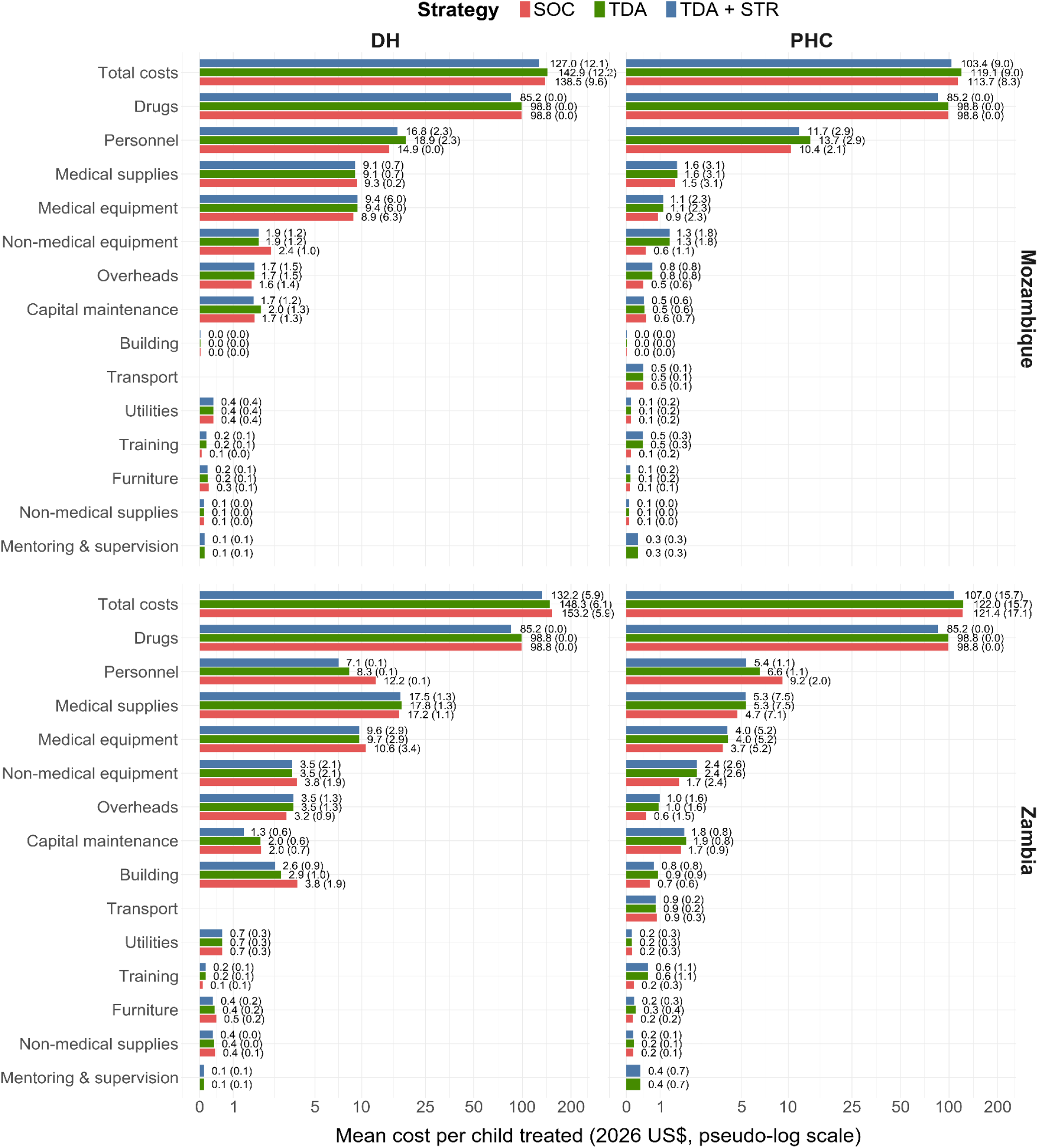
Cost per child treated for TB (including treatment costs) in the standard of care and the Decide-TB intervention. SOC: Standard-of-care; TDA: Treatment decision algorithm-based approach; TDA + STR: Treatment decision algorithm-based approach and shorter tuberculosis treatment regimen; DH: District hospital level; PHC: Primary health centre level

**Figure 2.**
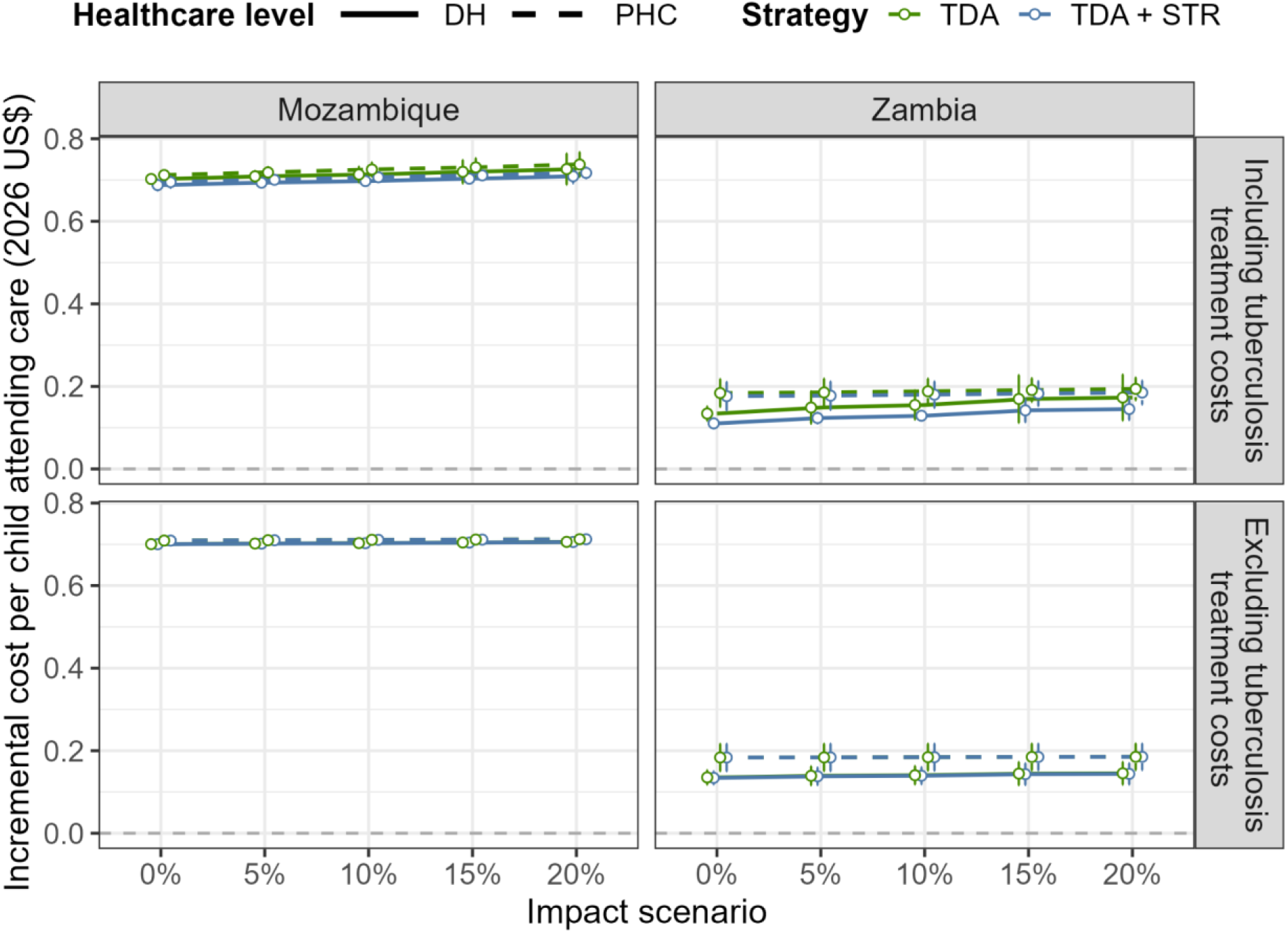
Incremental cost per child attending care compared to SOC (excluding and including TB treatment costs) as intervention impact on TB detection scenario by country. TDA: Treatment decision algorithm-based approach; TDA + STR: Treatment decision algorithm-based approach and shorter tuberculosis treatment regimen; DH: District hospital level; PHC: Primary health centre level

Across countries, healthcare levels and arms, funding sources for costs per child treated for TB were largely external, accounting for 76%-90% of total costs (**Figure 3**), largely due to drug costs, financially supported by The Global Fund, followed by medical supplies (cartridges for GeneXpert testing). Major contributors to total domestic costs were facility-based healthcare personnel and medical equipment costs (X-ray machines and GeneXpert machines).

**Figure 3.**
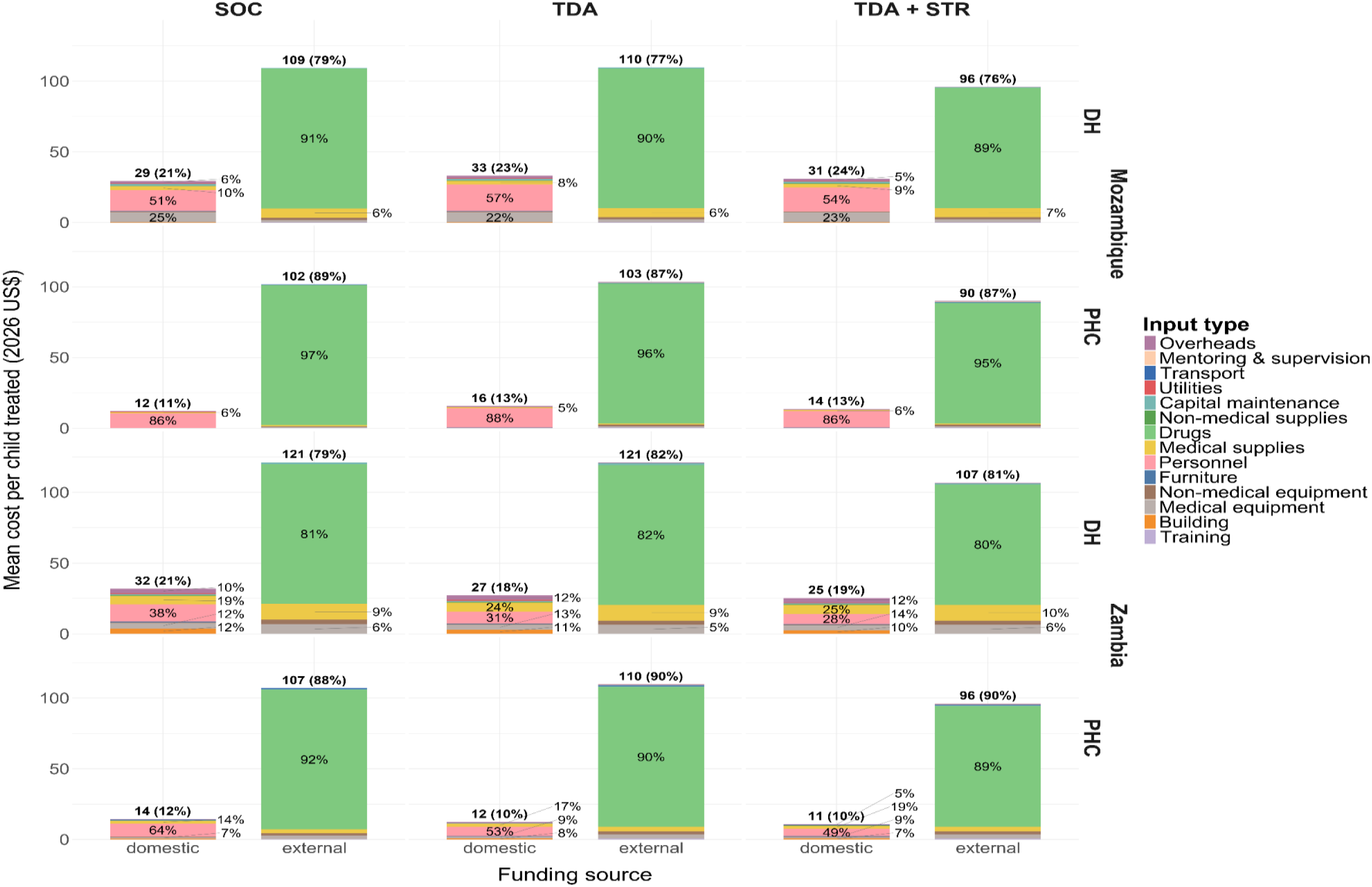
Cost per child treated for TB (including treatment costs) by intervention, cost inputs, healthcare level, funding source and country. SOC: Standard-of-care; TDA: Treatment decision algorithm-based approach; TDA + STR: Treatment decision algorithm-based approach and shorter tuberculosis treatment regimen; DH: District hospital level; PHC: Primary health centre level

Across countries, arms and healthcare levels, mean cost per child treated was lower for younger age groups, driven by lower drug costs, and HIV-negative status explained by lower testing costs (**Appendix Figure 3**). We also report on costs per healthcare activity by country, arm and healthcare level in **Appendix Table 3**.

### 3.3. Sensitivity analysis

Cost estimates were robust to our assumptions (**Appendix figure 2**) and ranged in Mozambique at DH-level: US$114.70-US$145.70 (base: US$127.00) and PHC-level: US$95.80-US$111.10 (base: US$103.40) and in Zambia at DH-level: US$119.40-US$148.60 (base: US$132.20) and PHC-level: US$97.60-US$117.50 (base: US$107.00).

## DISCUSSION

Our study estimated the costs of implementing a comprehensive TDA-based approach for paediatric TB in Mozambique and Zambia. Costs per child treated for TB generally increased slightly with the introduction of TDAs without STRs, but decreased when they were combined with STRs. Anti-TB drugs were the largest cost driver, and external funding accounted for 76%-90% of total costs.

A systematic review from 2023 on economic evaluations for paediatric pulmonary diseases found only one study focusing on tuberculosis.^13,14^ Our findings complement the more recent but scarce literature on economic evaluations of paediatric TB diagnosis.^6,15–20^ The TB-Speed decentralisation analysis assessed the cost-effectiveness and budget implications of decentralising childhood TB diagnosis across six high-burden countries, demonstrating the need to consider local service organisation, diagnostic access and implementation costs when evaluating decentralised strategies.^18^. In children hospitalised with SAM, d’Elbée et al. found that TDA-based approaches were highly cost-effective compared with standard care, with incremental cost-effectiveness ratios of $34-$51 per disability-adjusted life-year averted.^6^ Gaeddert et al. similarly demonstrated that diagnostic costs and potential overtreatment influence the cost-effectiveness of integrated TDAs.^7^

This study focused on estimating implementation and unit costs rather than determining whether the Decide TB intervention is cost-effective. Its findings provide essential empirical inputs for subsequent economic evaluations by quantifying resource use and costs across countries, healthcare levels, patient groups and diagnostic pathways. Cost drivers were related to TB treatment (drugs, staff) costs rather than TB diagnosis costs, showing that implementation of TDAs is relatively low cost. When estimating cost per child attending care, minor cost differences were observed when including/excluding TB treatment costs, suggesting that costs were driven by implementing systematic TB screening.

Disaggregating by funding source supports budget impact analyses that estimate the financial consequences of adoption and scale-up for governments and external funders. The activity-level cost estimates can inform decision models, while the observed differences between PHCs and DHs allow for setting-specific scenarios. Combined with effectiveness outcomes from the Decide TB trial, these data will inform a within-trial CEA and modelling to assess cost-effectiveness, affordability and resource allocation under implementation scenarios.

A major strength of the study is its contribution of primary costing evidence for a comprehensive paediatric TDA-based approach under routine conditions across two high-TB-burden countries, Mozambique and Zambia. The analysis incorporates data from health facilities, including time-and-motion data at both PHC and DH levels, improving its relevance to real-world programme implementation. The ingredient-based costing approach captures multiple resource categories, including personnel, medicines, diagnostics, medical equipment, training, and supervision. Additionally, disaggregation by funding source provides a multipayer perspective, distinguishing domestic government expenditure from externally financed inputs. This is particularly relevant because external sources accounted for 76% to 90% of estimated costs, highlighting potential vulnerabilities associated with donor dependence. Reporting costs per child treated, per child attending care and per healthcare activity supports programme budgeting, resource allocation and future economic modelling. Sensitivity analysis further demonstrates the robustness of estimates to selected costing assumptions.

Several limitations should be considered when interpreting these findings. First, HCWs’ time was based on reported timesheets rather than direct observation, introducing potential recall and reporting errors, whose magnitude may vary across cadres and workloads. We mitigated this through standardised data collection tools. Costs and outcomes are volume-dependent, and the relationship is not necessarily linear because costs comprise both fixed and variable components. To address this, the costing approach explicitly disaggregated fixed and variable inputs and evaluated uncertainty across plausible impact scenarios. Cluster-level differences in facility capacity, service organisation, patient mix and referral patterns may further influence costs. Applying the same costing methods across all facilities and accounting for relevant differences helped limit their influence.

To our knowledge, this is the first study that provides empirical evidence on the costs of implementing comprehensive TDAs for paediatric TB. Future research should prioritise the cost-effectiveness analysis of the Decide TB project, integrating clinical outcomes with the cost estimates presented here. Country-specific budget impact analyses should subsequently assess the affordability of national implementation under alternative coverage, case detection and financing scenarios, particularly given the substantial contribution of external funding. Further studies should estimate cost functions to characterise relationships between service volumes, fixed and variable costs, facility-level characteristics and above-service-level costs. Together, these analyses can guide sustainable financing and evidence-informed paediatric TB policy.

Routine use of TDAs may not substantially increase cost per child treated for tuberculosis. Heavy reliance on external funding should be accounted for in financial planning to integrate TDAs in national scale-up strategies.

## Data Availability

Aggregated data for all analyses are publicly available on a GitHub repository under a Creative Commons Attribution (CC BY) licence (URL:https://github.com/mdelbee/DTB_cost_analysis).

## Acknowledgements

The authors thank healthcare workers and participating health facilities in Mozambique and Zambia for their contributions to data collection, including completing staff time-use records. We acknowledge the collaboration of the national tuberculosis programmes, country research teams and the wider Decide-TB study group in supporting the implementation of the study and the collection of data used in this analysis. We also acknowledge the role of The Global Fund in supporting the provision of anti-tuberculosis medicines included in the costing analysis. We are grateful to all individuals who contributed to the study and consented to being acknowledged.

## DECLARATIONS

### Authors Contribution2

MdE and PJD conceived the study. CL and NJM conducted data collection, CL and MdE conducted data analysis and drafted the manuscript. MK, NM and PN supported data collection. AM, BJ, CC, OM, CK, MdE, PJD contributed to study implementation, interpretation of findings, manuscript development and/or manuscript review and revision. All authors reviewed and approved the final version of the manuscript. The Decide-TB Study Group contributed to the development and implementation of the Decide-TB study.

### Ethics Approval

The Decide-TB trial received ethical approval from the relevant ethics committees in Mozambique, including the Instituto Nacional de Saúde review board and the National Committee for Bioethics in Health, and in Zambia, including the University of Zambia Biomedical Research Ethics Committee (reference no. 4292–2023)and the National Health Research Authority (reference no. NHREB001/24/11/2023). The health economic analyses were conducted within the approved study protocol in line with the developed health economics plan.

### Trial registration

Decide-TB trial, ClinicalTrials.gov identifier NCT06593080.

## APPENDIX

### Supplementary methods

**Appendix Figure 1.**
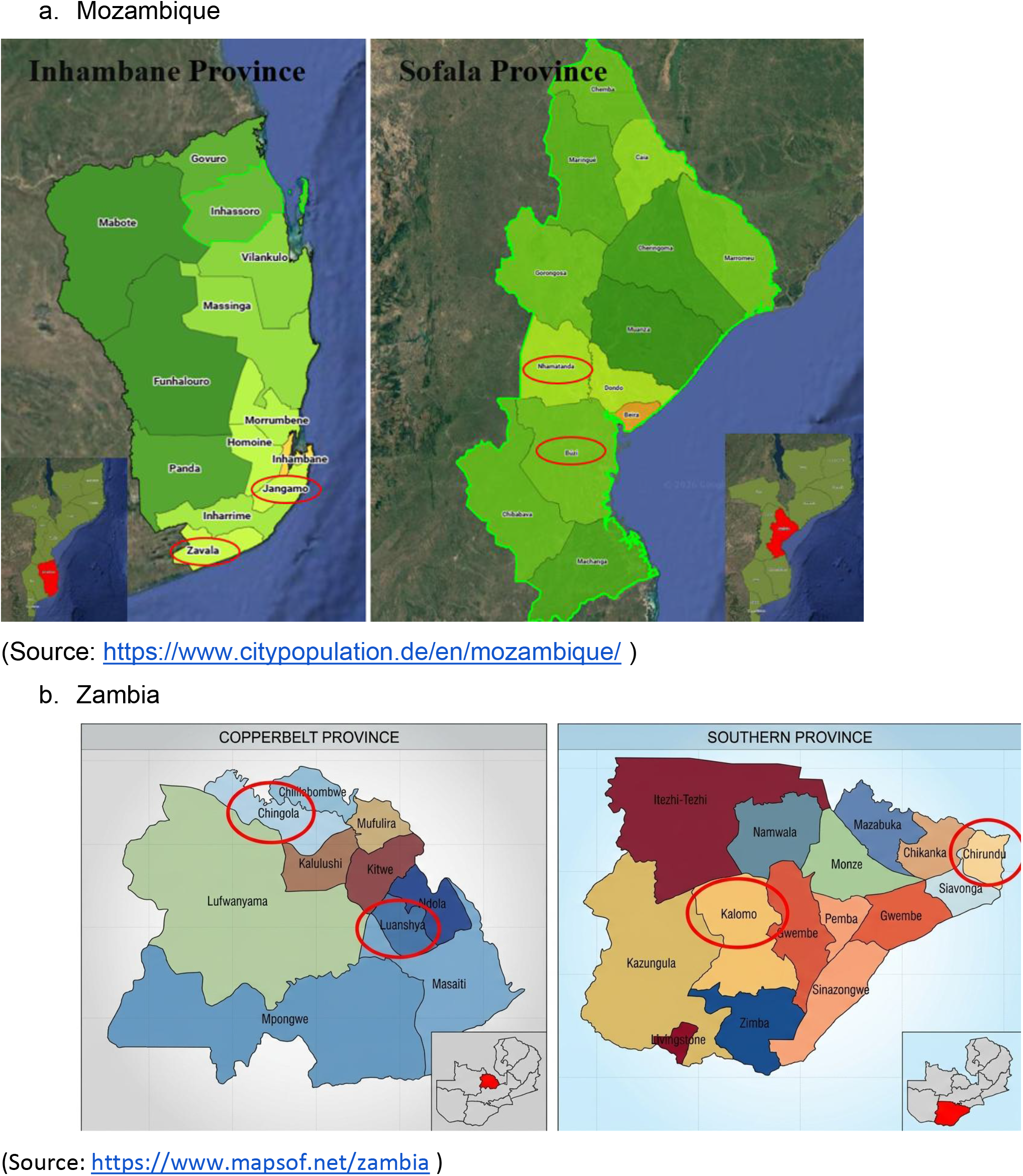
Map of district locations.

**Appendix Text 1.** Patient care pathways in Mozambique and Zambia

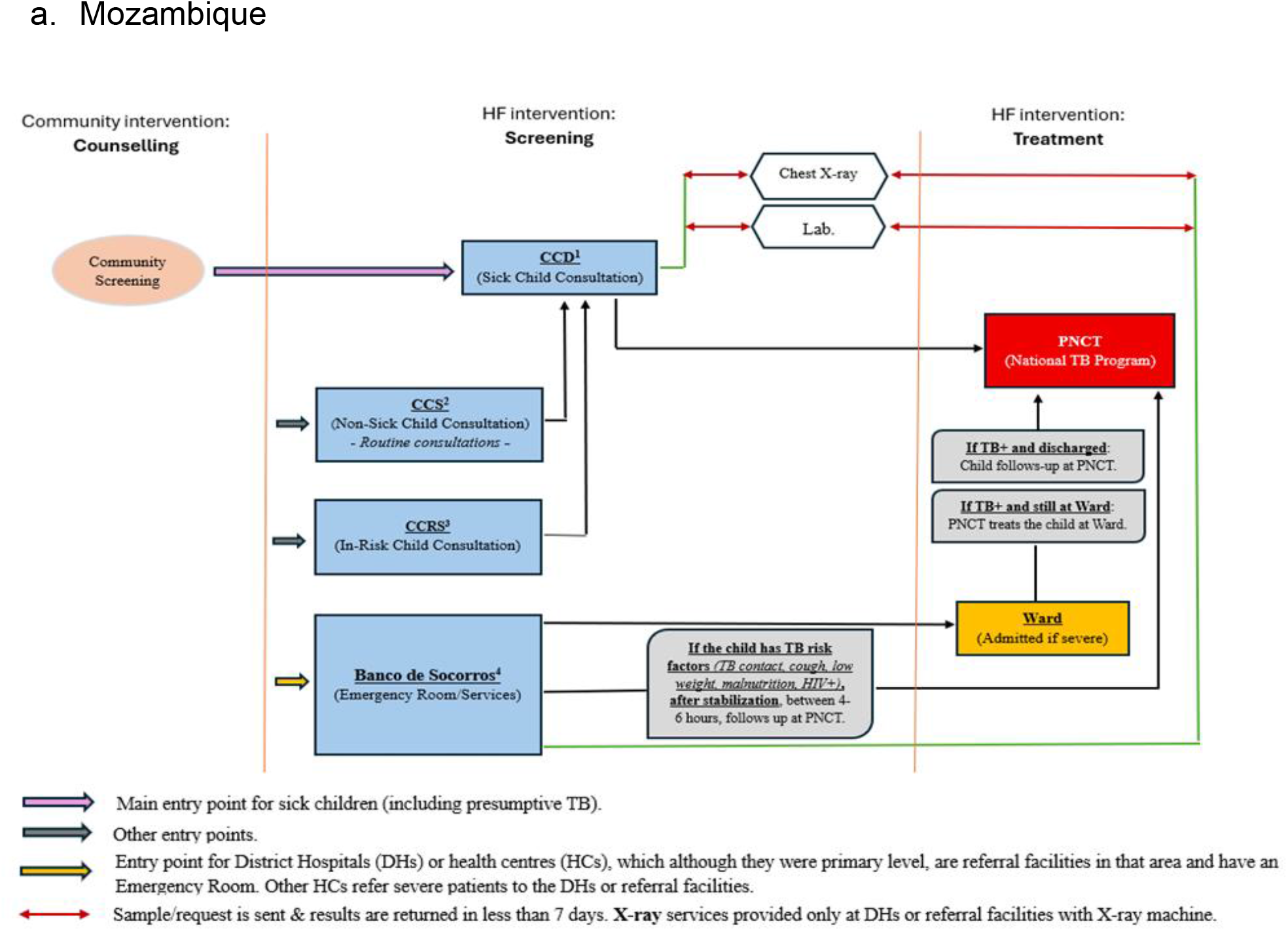

**^1^**When the child is presumptive or has risk factors (cough, TB contact, HIV+, SAM+, low weight), they go through the algorithm (TDA): if they score positive, they are referred to the PNCT (Programa Nacional de Controlo da Tuberculose) centre to start TB treatment; if they score negative, they receive clinical treatment, and they are told to return to the health facility (HF) 7 days later. In both cases, GeneXpert and chest X-ray are requested if they are being observed at a referral facility or in a facility annexed to the DH. When the GeneXpert is positive, the child is referred to the PNCT centre to start TB treatment; when GeneXpert is negative, but suggestive TB symptoms persist even after 7 days of clinical treatment, the child should start TB treatment at the PNCT centre; when GeneXpert is negative, the child is still sick, but has no TB-related symptoms, 7 days after clinical treatment, TB is ruled out, and other diseases are investigated.

**^2^**a) When a child has a cough and has no risk factors, they receive clinical treatment and are asked to return to the HF 7 days later if the cough doesn’t go away. On the 7th day, if the cough continues, the child undergoes the TDA and is referred to the CCD. b) When the child is TB Contact and has risk factors, they undergo the TDA and are immediately referred to the CCD.

**^3^**When a child is suspected of having TB, they start TB Preventive Treatment, and the child is referred to the CCD.

**^4^**Children with TB risk factors are kept in the Emergency room for 3-6 hours for observation. Afterwards, they are sent to the Ward where the TDA is done, and the GeneXpert and chest X-ray are requested. If they test positive for TB and are still admitted, the PNCT centre is requested to come and start treatment. If they test positive for TB and are discharged, the child follows outpatient treatment for TB. If the GeneXpert result is negative, another TDA is done, and if risk factors continue (e.g., cough, weight loss), the child starts TB Preventive Treatment and follows up with the PNCT centre after hospital discharge.

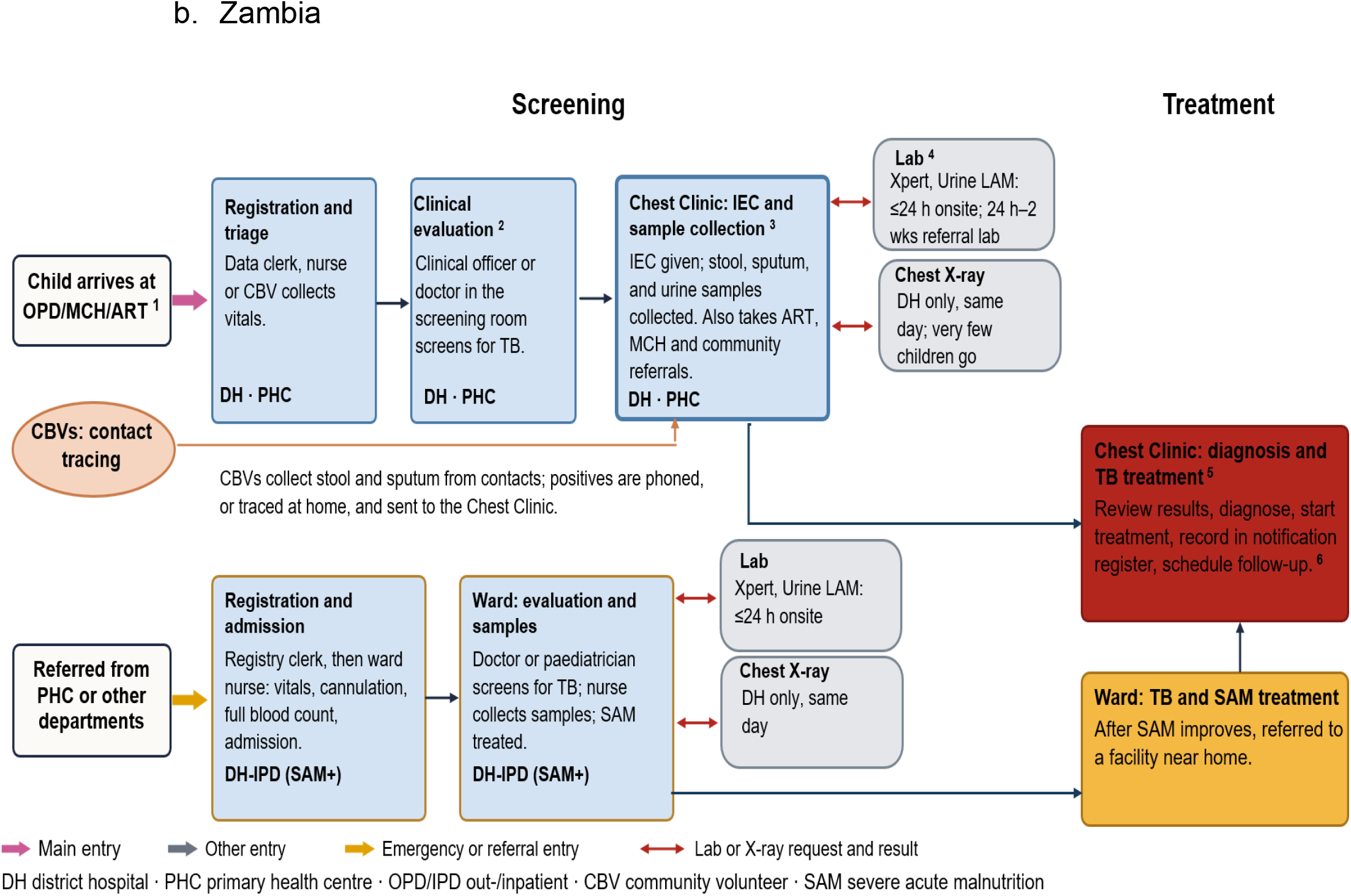

**^1^**Children from the Maternal and Child Health department (MCH) with signs of TB and SAM are sent to be attended to at OPD and thus follow the OPD flow. TB presumptive children from ART are clinically evaluated (clinical assessment) within the department and are only referred to the chest clinic for initiation of treatment.

**^2^**TB screening is currently being done only in the screening room, alongside the clinical evaluation, by the clinical officer and not by the time the patient reaches the triage. If a patient is diagnosed with SAM, they are referred to the DH for treatment in the pediatric ward, and TB services are also received from the DH.

**^3^**All PHC facilities should have a dedicated Chest Clinic managed by a TB focal point person; if not, a space is provided for the TB focal point person to operate from.

Some children from PHC are also referred to the DH for Chest X-ray (CXR). When children are referred for CXR at the DH, the turnaround time is within the same day (dependent on the number of people accessing X-rays at the DH). For children who are unable to produce sputum or stool at the time of the visit, the parents are given a specimen container and requested to bring the sample to the chest clinic the following day (sometimes community-based volunteers (CBVs) can be sent to collect the samples from the parents who were given the specimen container). Samples are referred to another facility for testing if the facility has no on-site lab.

**^4^**When a facility has an on-site lab with no GeneXpert, only Urine LAM for eligible patients (such as children living with HIV) and sputum smear microscopy are conducted at the facility lab, but samples for GeneXpert testing are referred to a referral lab for testing.

**^5^**All PHCs can initiate treatment and conduct follow-up medical visits. They also receive patients for follow-up from other facilities for continuation of treatment.

**^6^**CBVs are sent for contact tracing of TB notifications. CBVs collect samples (stool and sputum) from all contacts for testing. Contacts with positive samples are called directly to the Chest Clinic for treatment initiation by the TB focal point person by phone or, if unreachable, CBVs locate the contacts at their homes and refer them to the Chest Clinic.

**Appendix Table 1.** The CHEERS 2022 checklist.

| **Section/topic** | **Item No** | **Guidance for reporting** | **Reported in section** |
|---|---|---|---|
| **Title** |  |  |  |
| Title | 1 | Identify the study as an economic evaluation and specify the interventions being compared. | Title |
| **Abstract** |  |  |  |
| Abstract | 2 | Provide a structured summary that highlights context, key methods, results, and alternative analyses. | Abstract |
| **Introduction** |  |  |  |
| Background and objectives | 3 | Give the context for the study, the study question, and its practical relevance for decision-making in policy or practice. | Introduction, paragraphs 1–4 (study context, objectives and policy relevance). |
| **Methods** |  |  |  |
| Health economic analysis plan | 4 | Indicate whether a health economic analysis plan was developed and where available. | Methods section 2.5, Ethics (HEAP developed jointly; reference 14 |
| Study population | 5 | Describe characteristics of the study population (such as age range, demographics, socioeconomic, or clinical characteristics). | Methods 2.1–2.3; Table 1; Appendix Text 1. Patient care pathways in Mozambique and Zambia |
| Setting and location | 6 | Provide relevant contextual information that may influence findings. | Methods section 2.1; Table 1; Appendix Text 1. Patient care pathways in Mozambique and Zambia |
| Comparators | 7 | Describe the interventions or strategies being compared and why chosen. | Methods sections 2.1 and 2.4 (SOC, TDA, and TDA+STR described). |
| Perspective | 8 | State the perspective(s) adopted by the study and why chosen. | Methods 2.2 (provider perspective; costs disaggregated by domestic and external funding source). |
| Time horizon | 9 | State the time horizon for the study and why appropriate. | Methods 2.2–2.4 |
| Discount rate | 10 | Report the discount rate(s) and reason chosen. | Methods 2.4 (3% discount rate for annualising equipment costs, with reference 12). |
| Selection of outcomes | 11 | Describe what outcomes were used as the measure(s) of benefit(s) and harm(s). | Methods 2.3–2.4 (cost per child treated for TB and cost per child attending care; hypothetical case-detection scenarios). |
| Measurement of outcomes | 12 | Describe how outcomes used to capture benefit(s) and harm(s) were measured. | Methods 2.3 and Results 3.1 |
| Valuation of outcomes | 13 | Describe the population and methods used to measure and value outcomes. | Not applicable / not reported: outcomes are not valued in health units or utility measures; this is a costing study, not a full CEA. |
| Measurement and valuation of resources and costs | 14 | Describe how costs were valued. | Methods 2.2 and 2.4 (ingredient-based costing; resource quantities × unit costs; labour, medicines, consumables, equipment, training, supervision and overheads). |
| Currency, price date, and conversion | 15 | Report the dates of the estimated resource quantities and unit costs, plus the currency and year of conversion. | Methods 2.4 (2026 US dollars; annual CPI adjustment; resource data periods in 2.2). |
| Rationale and description of model | 16 | If modelling is used, describe in detail and why it is used. Report if the model is publicly available and where it can be accessed. | Not applicable: no decision-analytic model reported. Cost calculations and hypothetical impact scenarios are described in Methods 2.3–2.4. |
| Analytics and assumptions | 17 | Describe any methods for analysing or statistically transforming data, any extrapolation methods, and approaches for validating any model used. | Methods 2.3–2.4; Results 3.1 and 3.3 (assumptions, five hypothetical detection scenarios, cost formula and one-way sensitivity analysis). Model validation is not applicable/not reported. |
| Characterising heterogeneity | 18 | Describe any methods used for estimating how the results of the study vary for subgroups. | Methods 2.4; Results 3.3; Table 2 and Appendix |
| Characterising distributional effects | 19 | Describe how impacts are distributed across different individuals or adjustments made to reflect priority populations. | Not reported: no explicit distributional-effects analysis or equity adjustment. Subgroup cost differences are presented in Results 3 and Appendix. |
| Characterising uncertainty | 20 | Describe methods to characterise any sources of uncertainty in the analysis. | Methods 2.4; Results 3.3; Appendix sensitivity-analysis figure (discount rate, equipment life years, shipping, transport and maintenance costs varied). |
| Approach to engagement with patients and others affected by the study | 21 | Describe any approaches to engage patients or service recipients, the general public, communities, or stakeholders (such as clinicians or payers) in the design of the study. | Methods 2.2 and 2.5 (HCWs completed time sheets; investigators/economists developed the HEAP). |
| **Results** |  |  |  |
| Study parameters | 22 | Report all analytic inputs (such as values, ranges, references), including uncertainty or distributional assumptions. | Methods 2.2–2.4; Table 2; Appendix Tables 3–4 and Appendix sensitivity figure (inputs, unit costs, activity times, assumptions and ranges). |
| Summary of main results | 23 | Report the mean values for the main categories of costs and outcomes of interest and summarise them in the most appropriate overall measure. | Abstract Results; Results 3.1–3.3; Table 2 and Figures 1–3 (mean costs, cost drivers, payer shares and costs by strategy/country/facility level). |
| Effect of uncertainty | 24 | Describe how uncertainty about analytic judgments, inputs, or projections affect findings. Report the effect of choice of discount rate and time horizon, if applicable. | Results 3.3 and Appendix sensitivity-analysis figure (ranges for cost per child treated under alternative assumptions). No discount-rate/time-horizon comparison is separately reported. |
| Effect of engagement with patients and others affected by the study | 25 | Report on any difference patient/service recipient, general public, community, or stakeholder involvement made to the approach or findings of the study | Methods |
| **Discussion** |  |  |  |
| Study findings, limitations, generalisability, and current knowledge | 26 | Report key findings, limitations, ethical or equity considerations not captured, and how these could affect patients, policy, or practice. | Discussion (key findings, comparison with prior studies, strengths, limitations, generalisability and implications); Methods 2.5 for ethics. |
| **Other relevant information** |  |  |  |
| Source of funding | 27 | Describe how the study was funded and any role of the funder in the identification, design, conduct, and reporting of the analysis | Declaration |
| Declaration of Competing Interest | 28 | Report authors conflicts of interest according to journal or International Committee of Medical Journal Editors requirements. | Declaration |

### Supplementary results

**Appendix Table 2.**
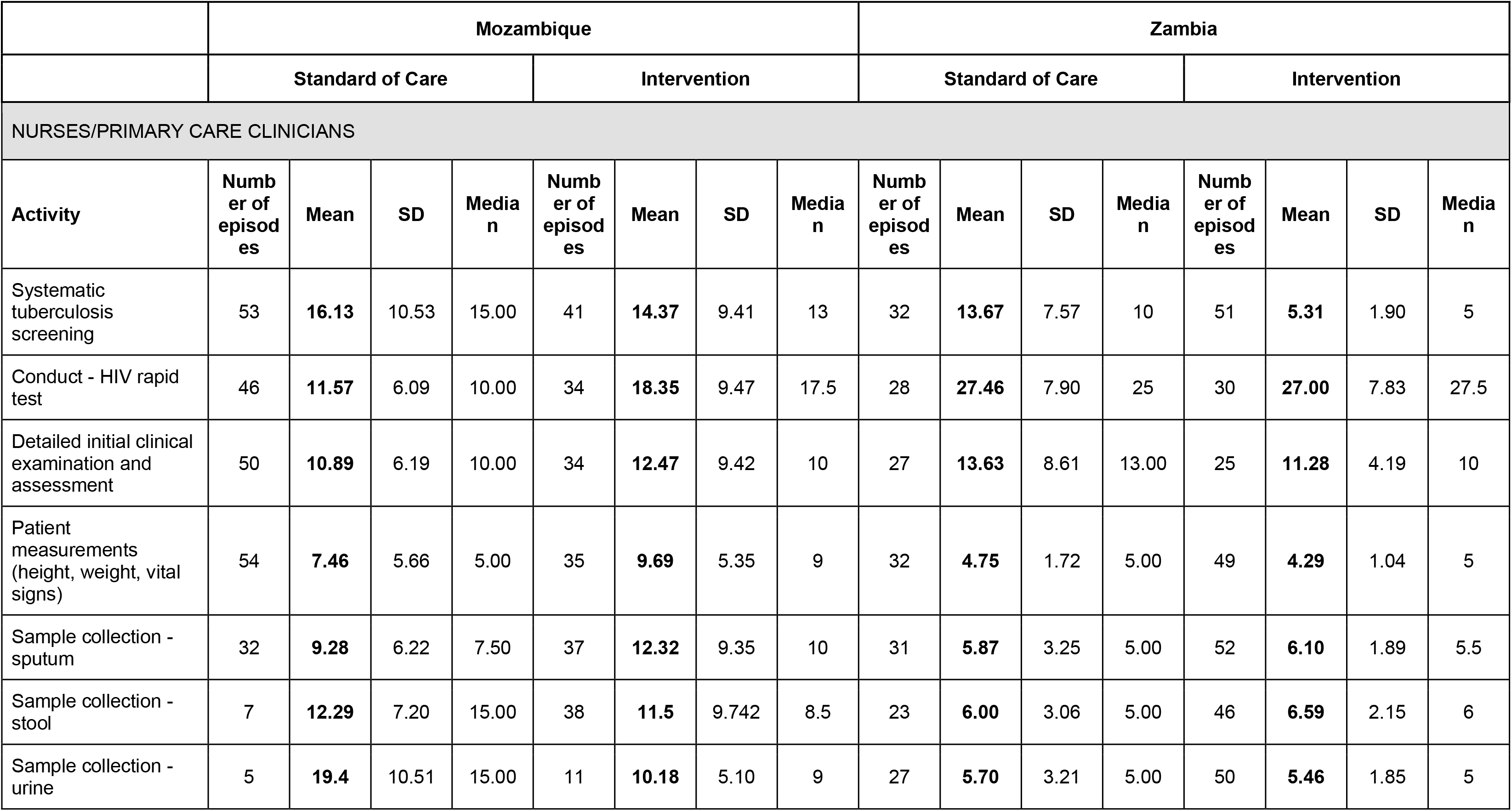
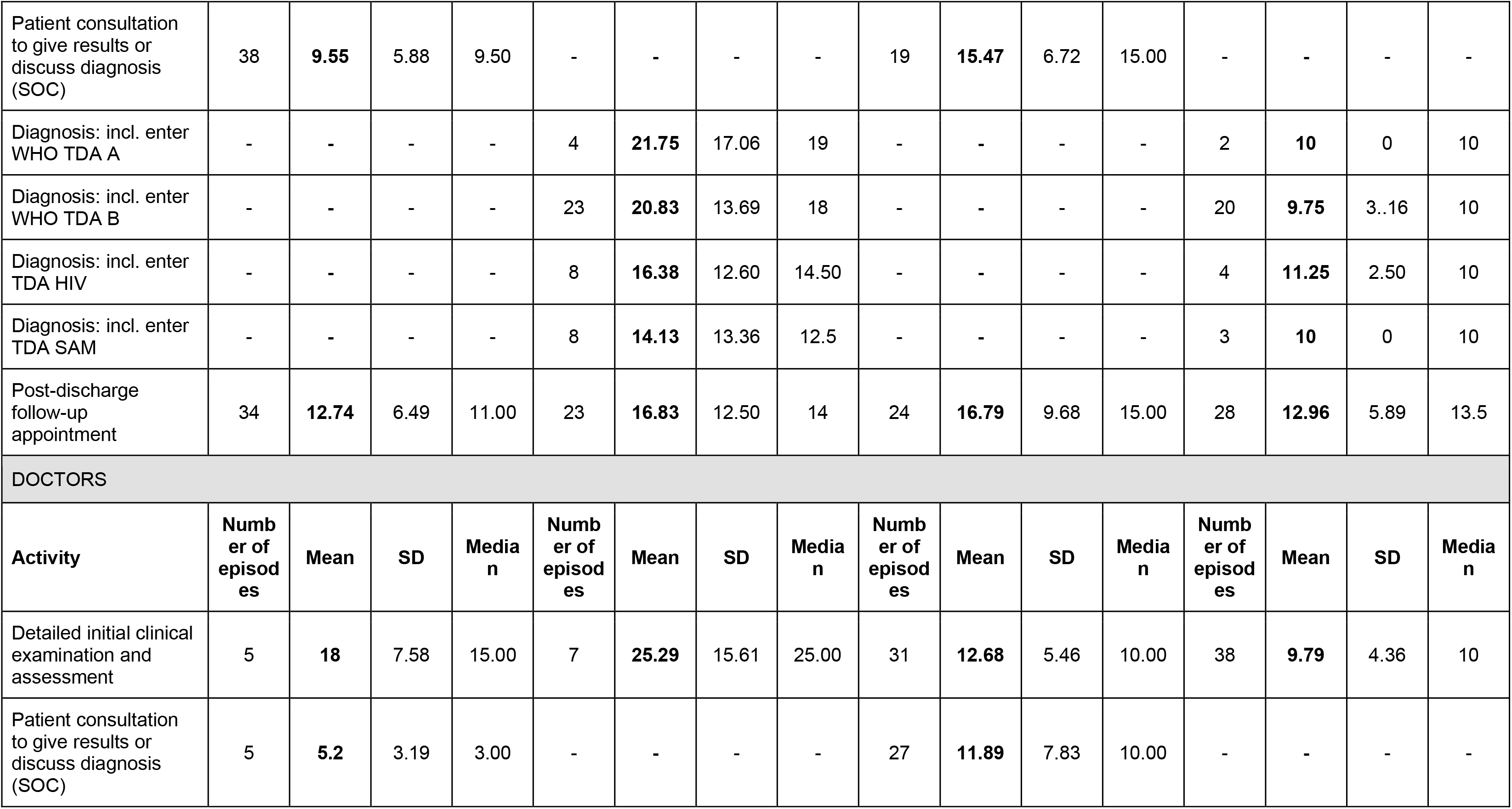
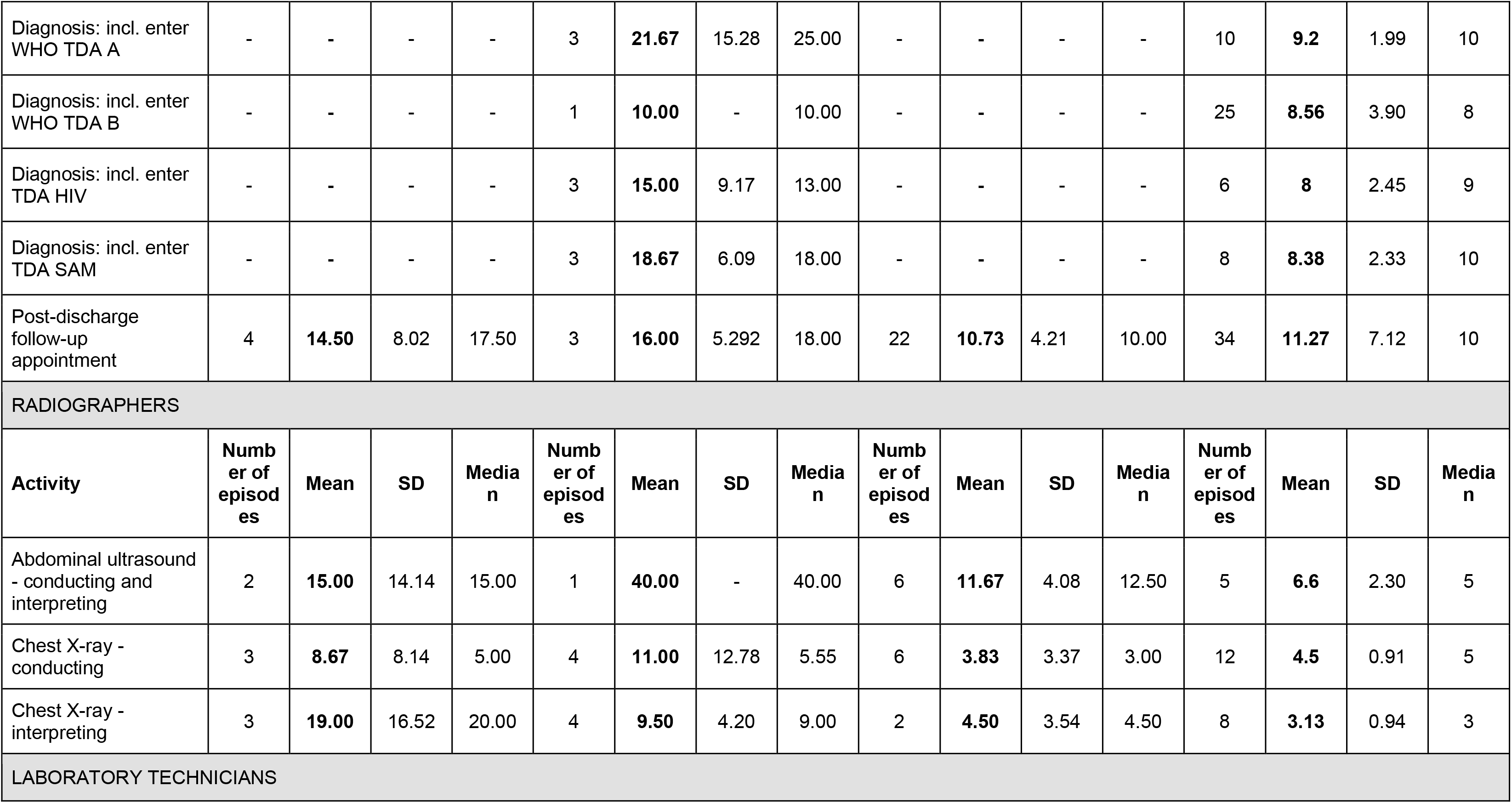
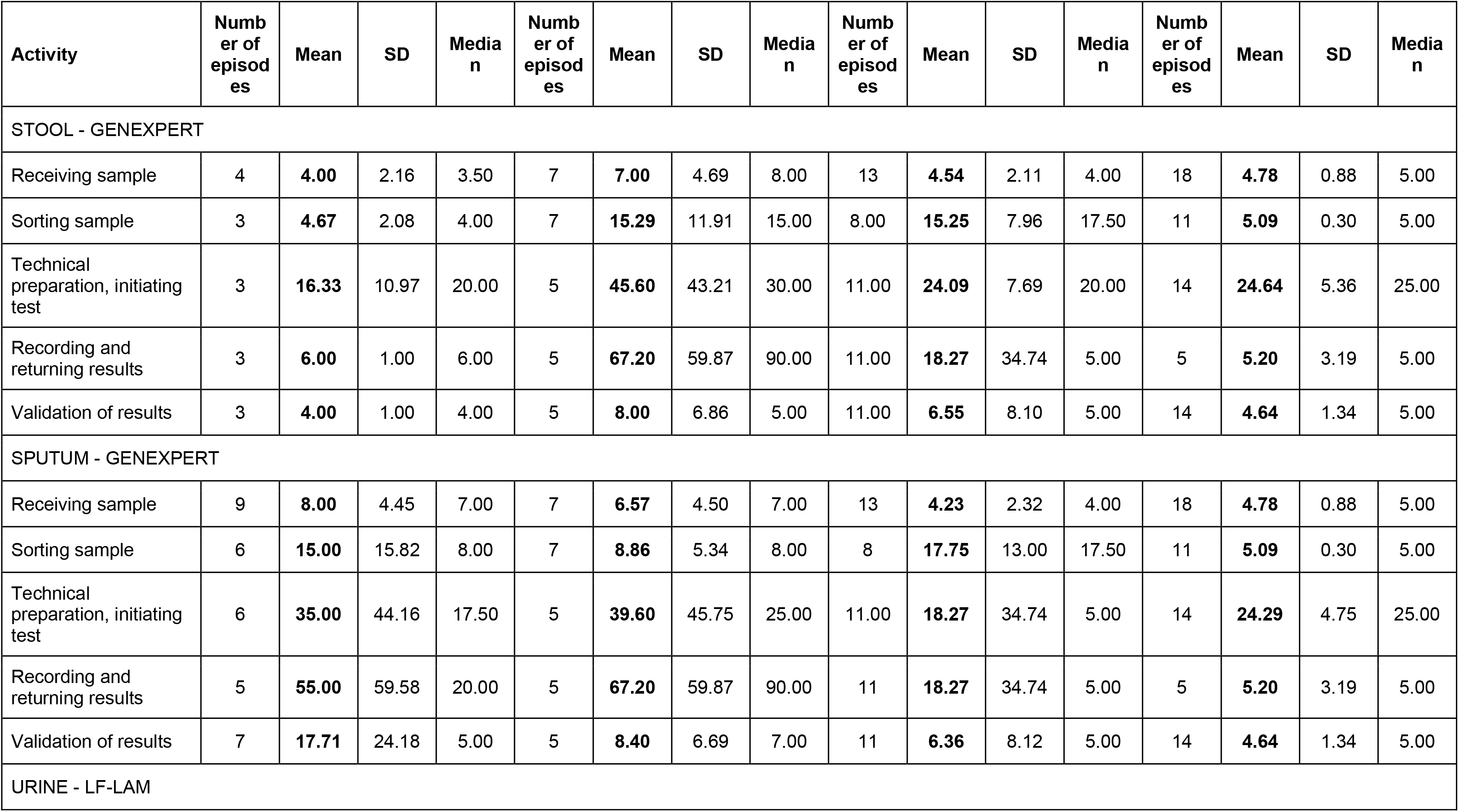
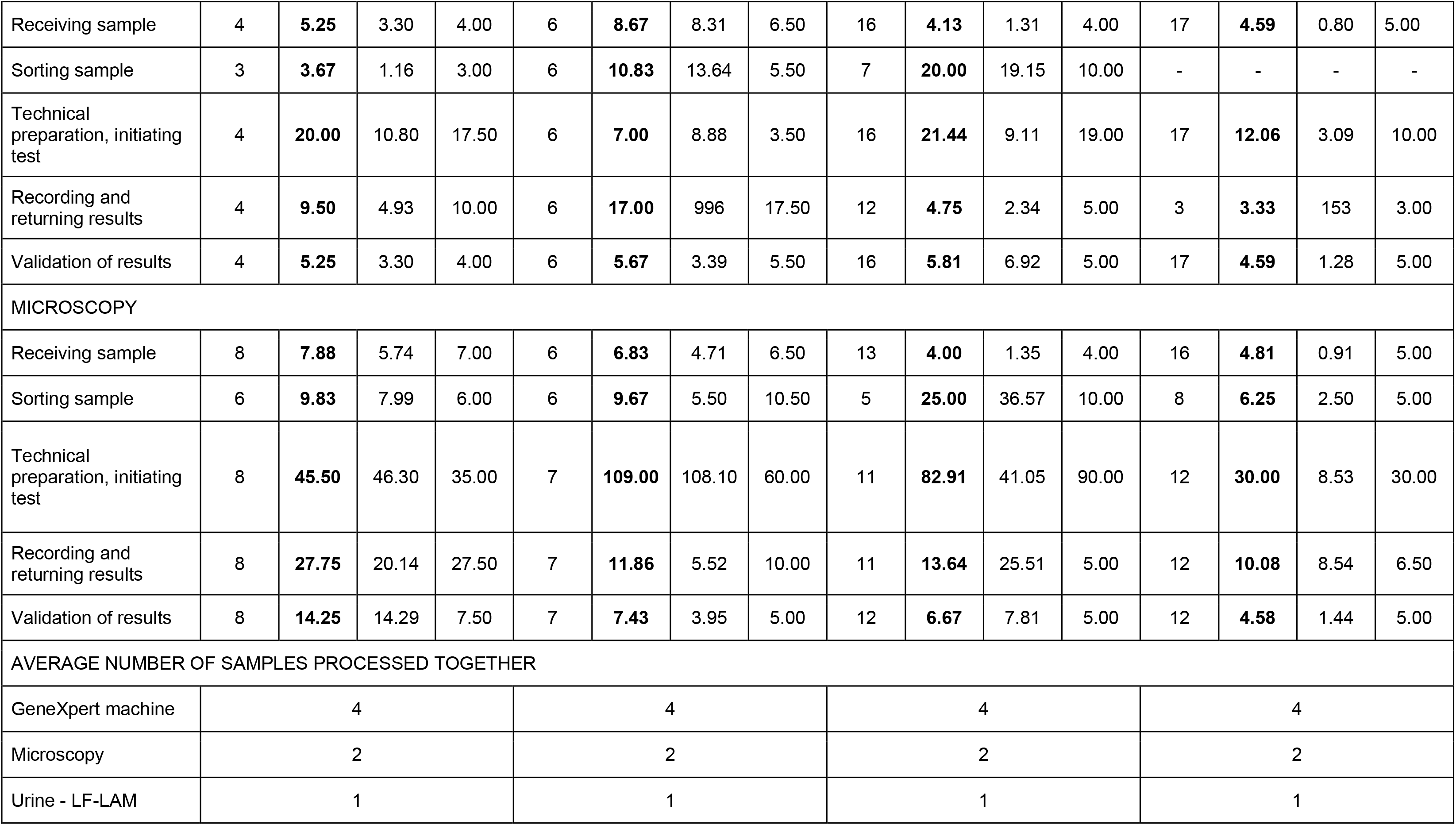
Length of Decide-TB activities (in minutes)

|  | **Mozambique** |  |  |  |  |  |  |  | **Zambia** |  |  |  |  |  |  |  |
|  | **Standard of Care** |  |  |  | **Intervention** |  |  |  | **Standard of Care** |  |  |  | **Intervention** |  |  |  |
|---|---|---|---|---|---|---|---|---|---|---|---|---|---|---|---|---|
| NURSES/PRIMARY CARE CLINICIANS |  |  |  |  |  |  |  |  |  |  |  |  |  |  |  |  |
| **Activity** | **Number of episodes** | **Mean** | **SD** | **Median** | **Number of episodes** | **Mean** | **SD** | **Median** | **Number of episodes** | **Mean** | **SD** | **Median** | **Number of episodes** | **Mean** | **SD** | **Median** |
| Systematic tuberculosis screening | 53 | **16.13** | 10.53 | 15.00 | 41 | **14.37** | 9.41 | 13 | 32 | **13.67** | 7.57 | 10 | 51 | **5.31** | 1.90 | 5 |
| Conduct - HIV rapid test | 46 | **11.57** | 6.09 | 10.00 | 34 | **18.35** | 9.47 | 17.5 | 28 | **27.46** | 7.90 | 25 | 30 | **27.00** | 7.83 | 27.5 |
| Detailed initial clinical examination and assessment | 50 | **10.89** | 6.19 | 10.00 | 34 | **12.47** | 9.42 | 10 | 27 | **13.63** | 8.61 | 13.00 | 25 | **11.28** | 4.19 | 10 |
| Patient measurements (height, weight, vital signs) | 54 | **7.46** | 5.66 | 5.00 | 35 | **9.69** | 5.35 | 9 | 32 | **4.75** | 1.72 | 5.00 | 49 | **4.29** | 1.04 | 5 |
| Sample collection - sputum | 32 | **9.28** | 6.22 | 7.50 | 37 | **12.32** | 9.35 | 10 | 31 | **5.87** | 3.25 | 5.00 | 52 | **6.10** | 1.89 | 5.5 |
| Sample collection - stool | 7 | **12.29** | 7.20 | 15.00 | 38 | **11.5** | 9.742 | 8.5 | 23 | **6.00** | 3.06 | 5.00 | 46 | **6.59** | 2.15 | 6 |
| Sample collection - urine | 5 | **19.4** | 10.51 | 15.00 | 11 | **10.18** | 5.10 | 9 | 27 | **5.70** | 3.21 | 5.00 | 50 | **5.46** | 1.85 | 5 |
| Patient consultation to give results or discuss diagnosis (SOC) | 38 | **9.55** | 5.88 | 9.50 | - | **-** | - | - | 19 | **15.47** | 6.72 | 15.00 | - | **-** | - | - |
| Diagnosis: incl. enter WHO TDA A | - | **-** | - | - | 4 | **21.75** | 17.06 | 19 | - | **-** | - | - | 2 | **10** | 0 | 10 |
| Diagnosis: incl. enter WHO TDA B | - | **-** | - | - | 23 | **20.83** | 13.69 | 18 | - | **-** | - | - | 20 | **9.75** | 3..16 | 10 |
| Diagnosis: incl. enter TDA HIV | - | **-** | - | - | 8 | **16.38** | 12.60 | 14.50 | - | **-** | - | - | 4 | **11.25** | 2.50 | 10 |
| Diagnosis: incl. enter TDA SAM | - | **-** | - | - | 8 | **14.13** | 13.36 | 12.5 | - | **-** | - | - | 3 | **10** | 0 | 10 |
| Post-discharge follow-up appointment | 34 | **12.74** | 6.49 | 11.00 | 23 | **16.83** | 12.50 | 14 | 24 | **16.79** | 9.68 | 15.00 | 28 | **12.96** | 5.89 | 13.5 |
| DOCTORS |  |  |  |  |  |  |  |  |  |  |  |  |  |  |  |  |
| **Activity** | **Number of episodes** | **Mean** | **SD** | **Median** | **Number of episodes** | **Mean** | **SD** | **Median** | **Number of episodes** | **Mean** | **SD** | **Median** | **Number of episodes** | **Mean** | **SD** | **Median** |
| Detailed initial clinical examination and assessment | 5 | **18** | 7.58 | 15.00 | 7 | **25.29** | 15.61 | 25.00 | 31 | **12.68** | 5.46 | 10.00 | 38 | **9.79** | 4.36 | 10 |
| Patient consultation to give results or discuss diagnosis (SOC) | 5 | **5.2** | 3.19 | 3.00 | - | **-** | - | - | 27 | **11.89** | 7.83 | 10.00 | - | **-** | - | - |
| Diagnosis: incl. enter WHO TDA A | - | **-** | - | - | 3 | **21.67** | 15.28 | 25.00 | - | **-** | - | - | 10 | **9.2** | 1.99 | 10 |
| Diagnosis: incl. enter WHO TDA B | - | **-** | - | - | 1 | **10.00** | - | 10.00 | - | **-** | - | - | 25 | **8.56** | 3.90 | 8 |
| Diagnosis: incl. enter TDA HIV | - | **-** | - | - | 3 | **15.00** | 9.17 | 13.00 | - | **-** | - | - | 6 | **8** | 2.45 | 9 |
| Diagnosis: incl. enter TDA SAM | - | **-** | - | - | 3 | **18.67** | 6.09 | 18.00 | - | **-** | - | - | 8 | **8.38** | 2.33 | 10 |
| Post-discharge follow-up appointment | 4 | **14.50** | 8.02 | 17.50 | 3 | **16.00** | 5.292 | 18.00 | 22 | **10.73** | 4.21 | 10.00 | 34 | **11.27** | 7.12 | 10 |
| RADIOGRAPHERS |  |  |  |  |  |  |  |  |  |  |  |  |  |  |  |  |
| **Activity** | **Number of episodes** | **Mean** | **SD** | **Median** | **Number of episodes** | **Mean** | **SD** | **Median** | **Number of episodes** | **Mean** | **SD** | **Median** | **Number of episodes** | **Mean** | **SD** | **Median** |
| Abdominal ultrasound - conducting and interpreting | 2 | **15.00** | 14.14 | 15.00 | 1 | **40.00** | - | 40.00 | 6 | **11.67** | 4.08 | 12.50 | 5 | **6.6** | 2.30 | 5 |
| Chest X-ray - conducting | 3 | **8.67** | 8.14 | 5.00 | 4 | **11.00** | 12.78 | 5.55 | 6 | **3.83** | 3.37 | 3.00 | 12 | **4.5** | 0.91 | 5 |
| Chest X-ray - interpreting | 3 | **19.00** | 16.52 | 20.00 | 4 | **9.50** | 4.20 | 9.00 | 2 | **4.50** | 3.54 | 4.50 | 8 | **3.13** | 0.94 | 3 |
| LABORATORY TECHNICIANS |  |  |  |  |  |  |  |  |  |  |  |  |  |  |  |  |
| **Activity** | **Number of episodes** | **Mean** | **SD** | **Median** | **Number of episodes** | **Mean** | **SD** | **Median** | **Number of episodes** | **Mean** | **SD** | **Median** | **Number of episodes** | **Mean** | **SD** | **Median** |
| STOOL - GENEXPERT |  |  |  |  |  |  |  |  |  |  |  |  |  |  |  |  |
| Receiving sample | 4 | **4.00** | 2.16 | 3.50 | 7 | **7.00** | 4.69 | 8.00 | 13 | **4.54** | 2.11 | 4.00 | 18 | **4.78** | 0.88 | 5.00 |
| Sorting sample | 3 | **4.67** | 2.08 | 4.00 | 7 | **15.29** | 11.91 | 15.00 | 8.00 | **15.25** | 7.96 | 17.50 | 11 | **5.09** | 0.30 | 5.00 |
| Technical preparation, initiating test | 3 | **16.33** | 10.97 | 20.00 | 5 | **45.60** | 43.21 | 30.00 | 11.00 | **24.09** | 7.69 | 20.00 | 14 | **24.64** | 5.36 | 25.00 |
| Recording and returning results | 3 | **6.00** | 1.00 | 6.00 | 5 | **67.20** | 59.87 | 90.00 | 11.00 | **18.27** | 34.74 | 5.00 | 5 | **5.20** | 3.19 | 5.00 |
| Validation of results | 3 | **4.00** | 1.00 | 4.00 | 5 | **8.00** | 6.86 | 5.00 | 11.00 | **6.55** | 8.10 | 5.00 | 14 | **4.64** | 1.34 | 5.00 |
| SPUTUM - GENEXPERT |  |  |  |  |  |  |  |  |  |  |  |  |  |  |  |  |
| Receiving sample | 9 | **8.00** | 4.45 | 7.00 | 7 | **6.57** | 4.50 | 7.00 | 13 | **4.23** | 2.32 | 4.00 | 18 | **4.78** | 0.88 | 5.00 |
| Sorting sample | 6 | **15.00** | 15.82 | 8.00 | 7 | **8.86** | 5.34 | 8.00 | 8 | **17.75** | 13.00 | 17.50 | 11 | **5.09** | 0.30 | 5.00 |
| Technical preparation, initiating test | 6 | **35.00** | 44.16 | 17.50 | 5 | **39.60** | 45.75 | 25.00 | 11.00 | **18.27** | 34.74 | 5.00 | 14 | **24.29** | 4.75 | 25.00 |
| Recording and returning results | 5 | **55.00** | 59.58 | 20.00 | 5 | **67.20** | 59.87 | 90.00 | 11 | **18.27** | 34.74 | 5.00 | 5 | **5.20** | 3.19 | 5.00 |
| Validation of results | 7 | **17.71** | 24.18 | 5.00 | 5 | **8.40** | 6.69 | 7.00 | 11 | **6.36** | 8.12 | 5.00 | 14 | **4.64** | 1.34 | 5.00 |
| URINE - LF-LAM |  |  |  |  |  |  |  |  |  |  |  |  |  |  |  |  |
| Receiving sample | 4 | **5.25** | 3.30 | 4.00 | 6 | **8.67** | 8.31 | 6.50 | 16 | **4.13** | 1.31 | 4.00 | 17 | **4.59** | 0.80 | 5.00 |
| Sorting sample | 3 | **3.67** | 1.16 | 3.00 | 6 | **10.83** | 13.64 | 5.50 | 7 | **20.00** | 19.15 | 10.00 | - | **-** | - | - |
| Technical preparation, initiating test | 4 | **20.00** | 10.80 | 17.50 | 6 | **7.00** | 8.88 | 3.50 | 16 | **21.44** | 9.11 | 19.00 | 17 | **12.06** | 3.09 | 10.00 |
| Recording and returning results | 4 | **9.50** | 4.93 | 10.00 | 6 | **17.00** | 996 | 17.50 | 12 | **4.75** | 2.34 | 5.00 | 3 | **3.33** | 153 | 3.00 |
| Validation of results | 4 | **5.25** | 3.30 | 4.00 | 6 | **5.67** | 3.39 | 5.50 | 16 | **5.81** | 6.92 | 5.00 | 17 | **4.59** | 1.28 | 5.00 |
| MICROSCOPY |  |  |  |  |  |  |  |  |  |  |  |  |  |  |  |  |
| Receiving sample | 8 | **7.88** | 5.74 | 7.00 | 6 | **6.83** | 4.71 | 6.50 | 13 | **4.00** | 1.35 | 4.00 | 16 | **4.81** | 0.91 | 5.00 |
| Sorting sample | 6 | **9.83** | 7.99 | 6.00 | 6 | **9.67** | 5.50 | 10.50 | 5 | **25.00** | 36.57 | 10.00 | 8 | **6.25** | 2.50 | 5.00 |
| Technical preparation, initiating test | 8 | **45.50** | 46.30 | 35.00 | 7 | **109.00** | 108.10 | 60.00 | 11 | **82.91** | 41.05 | 90.00 | 12 | **30.00** | 8.53 | 30.00 |
| Recording and returning results | 8 | **27.75** | 20.14 | 27.50 | 7 | **11.86** | 5.52 | 10.00 | 11 | **13.64** | 25.51 | 5.00 | 12 | **10.08** | 8.54 | 6.50 |
| Validation of results | 8 | **14.25** | 14.29 | 7.50 | 7 | **7.43** | 3.95 | 5.00 | 12 | **6.67** | 7.81 | 5.00 | 12 | **4.58** | 1.44 | 5.00 |
| AVERAGE NUMBER OF SAMPLES PROCESSED TOGETHER |  |  |  |  |  |  |  |  |  |  |  |  |  |  |  |  |
| GeneXpert machine | 4 |  |  |  | 4 |  |  |  | 4 |  |  |  | 4 |  |  |  |
| Microscopy | 2 |  |  |  | 2 |  |  |  | 2 |  |  |  | 2 |  |  |  |
| Urine - LF-LAM | 1 |  |  |  | 1 |  |  |  | 1 |  |  |  | 1 |  |  |  |

**Appendix Figure 2.**
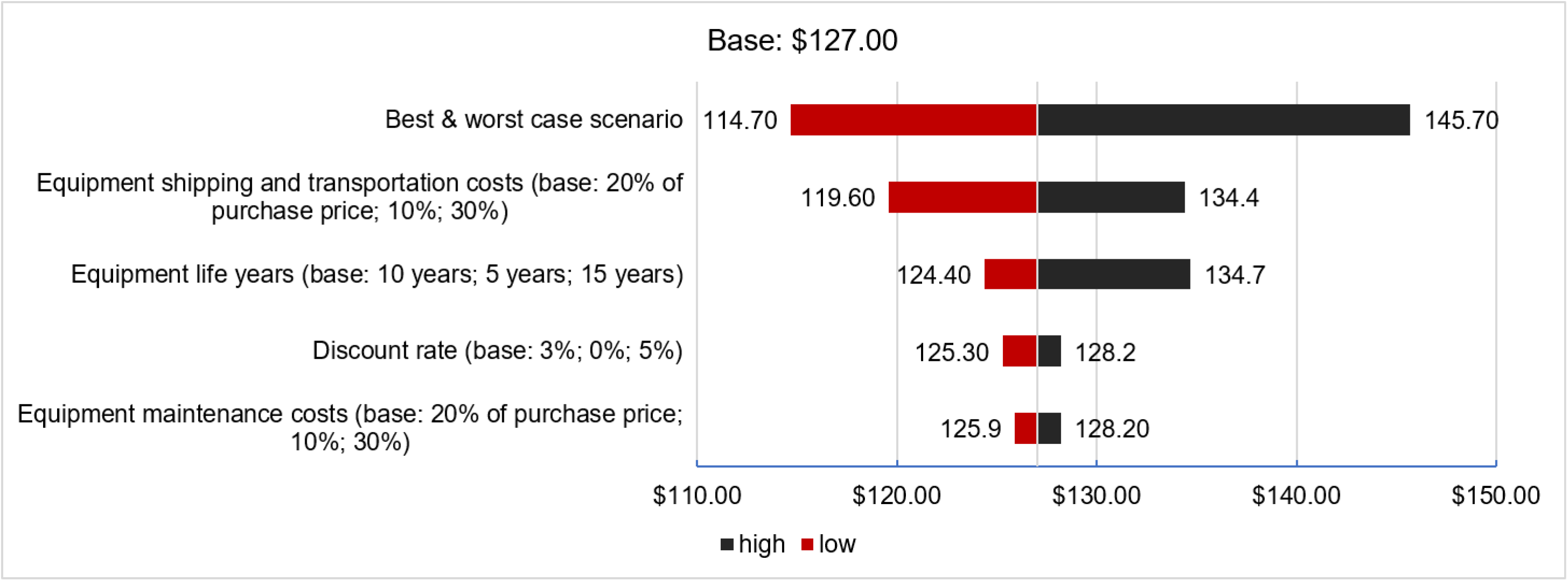
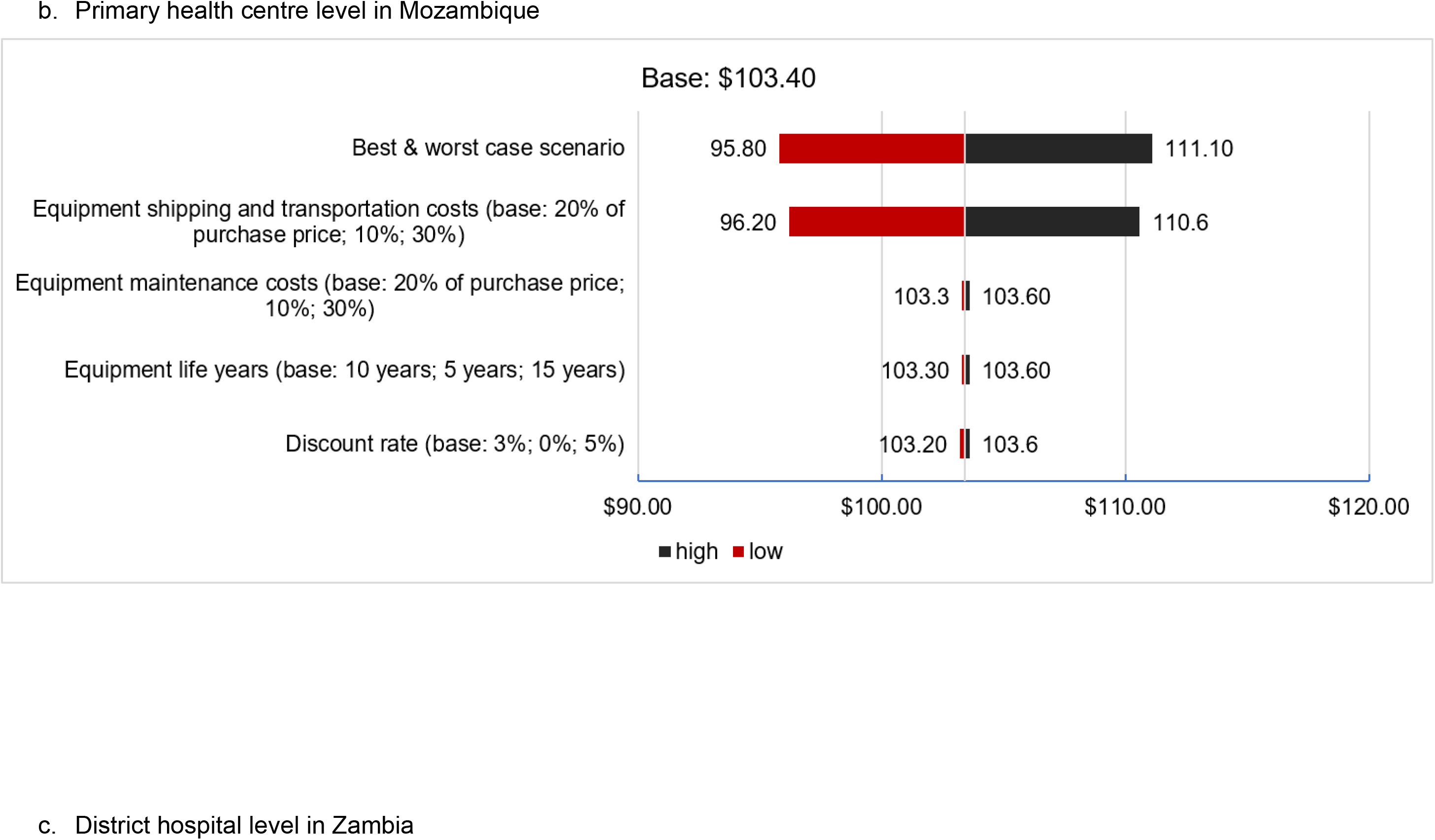
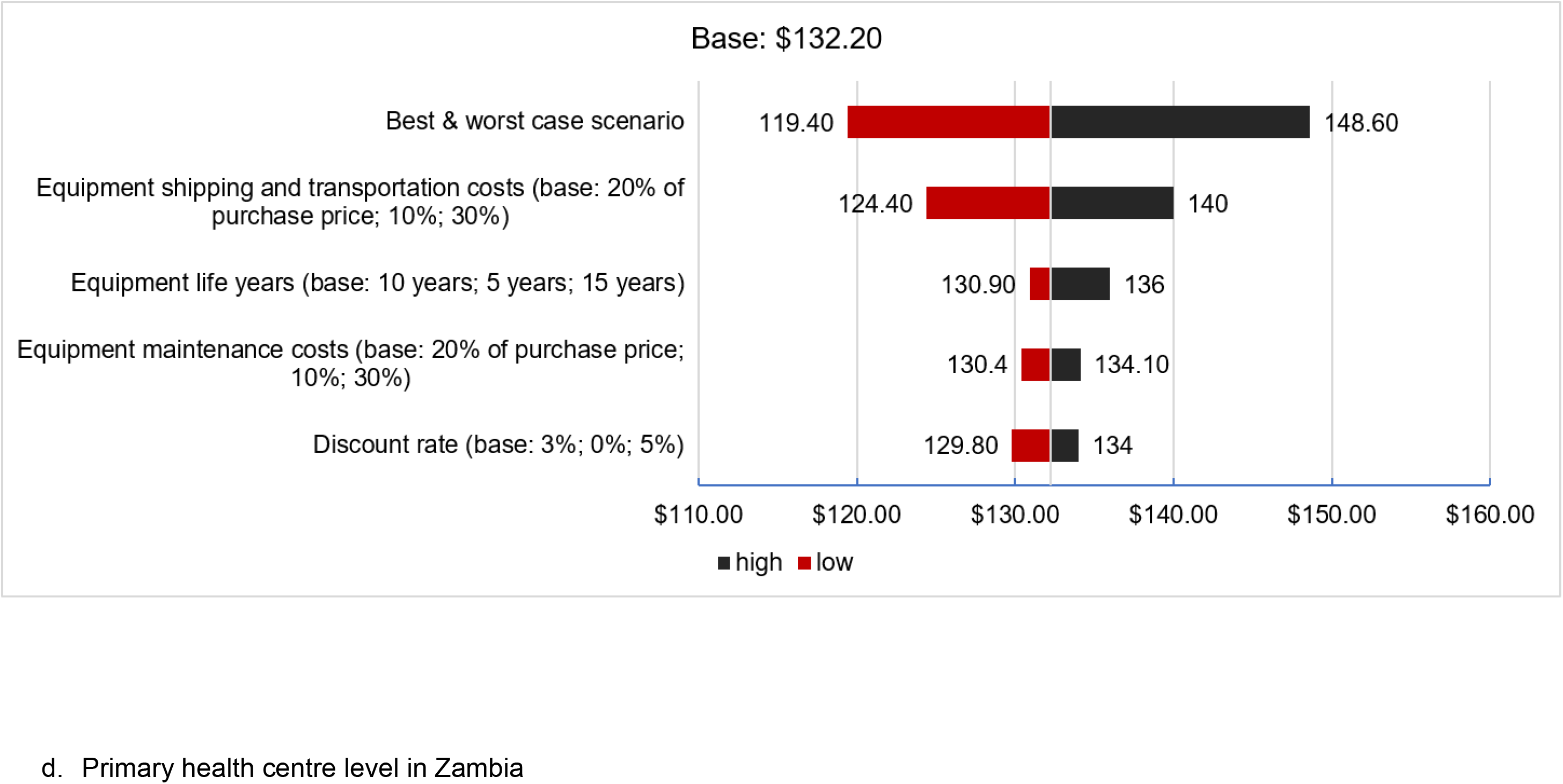
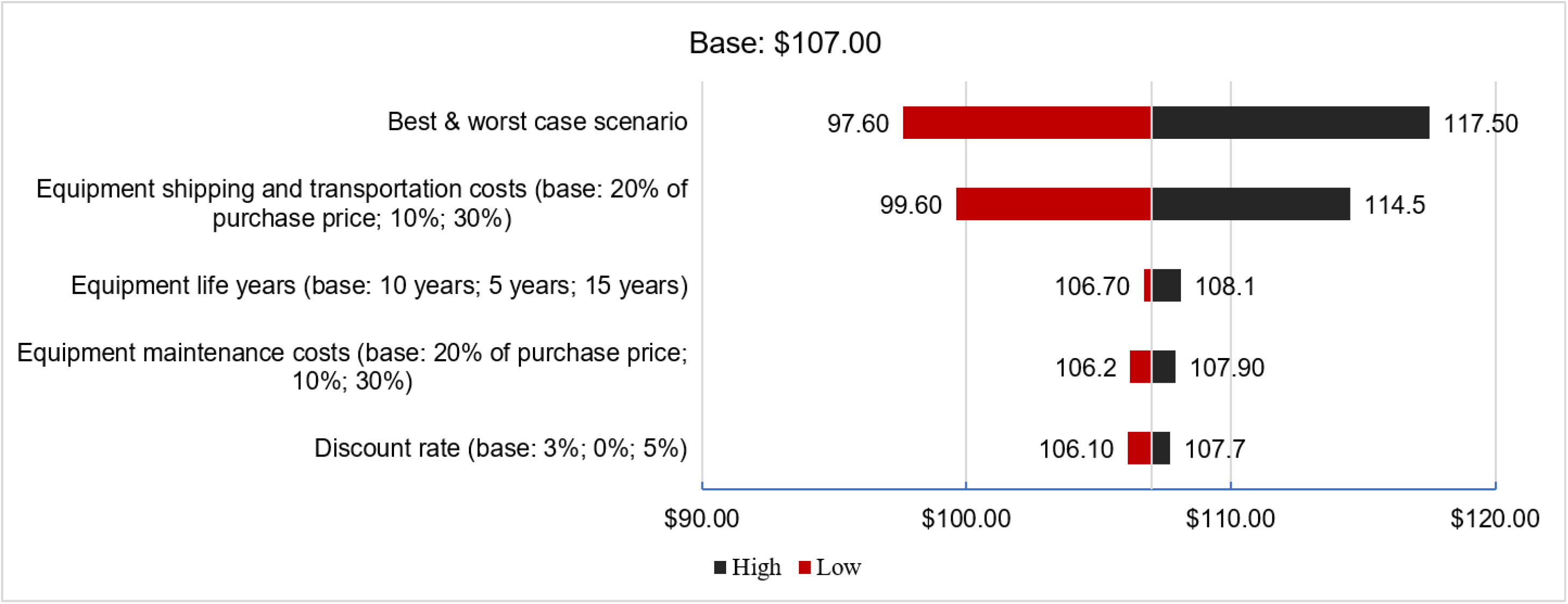
Sensitivity analysis on cost per child treated with the Decide-TB intervention. Best and worst case scenarios represent the combination of all parameters (equipment shipping, transportation, maintenance costs, equipment life years, discount rate) simultaneously set at ‘worst’ or ‘best’. Costs are reported in 2026 US$.

**Appendix Figure 3.**
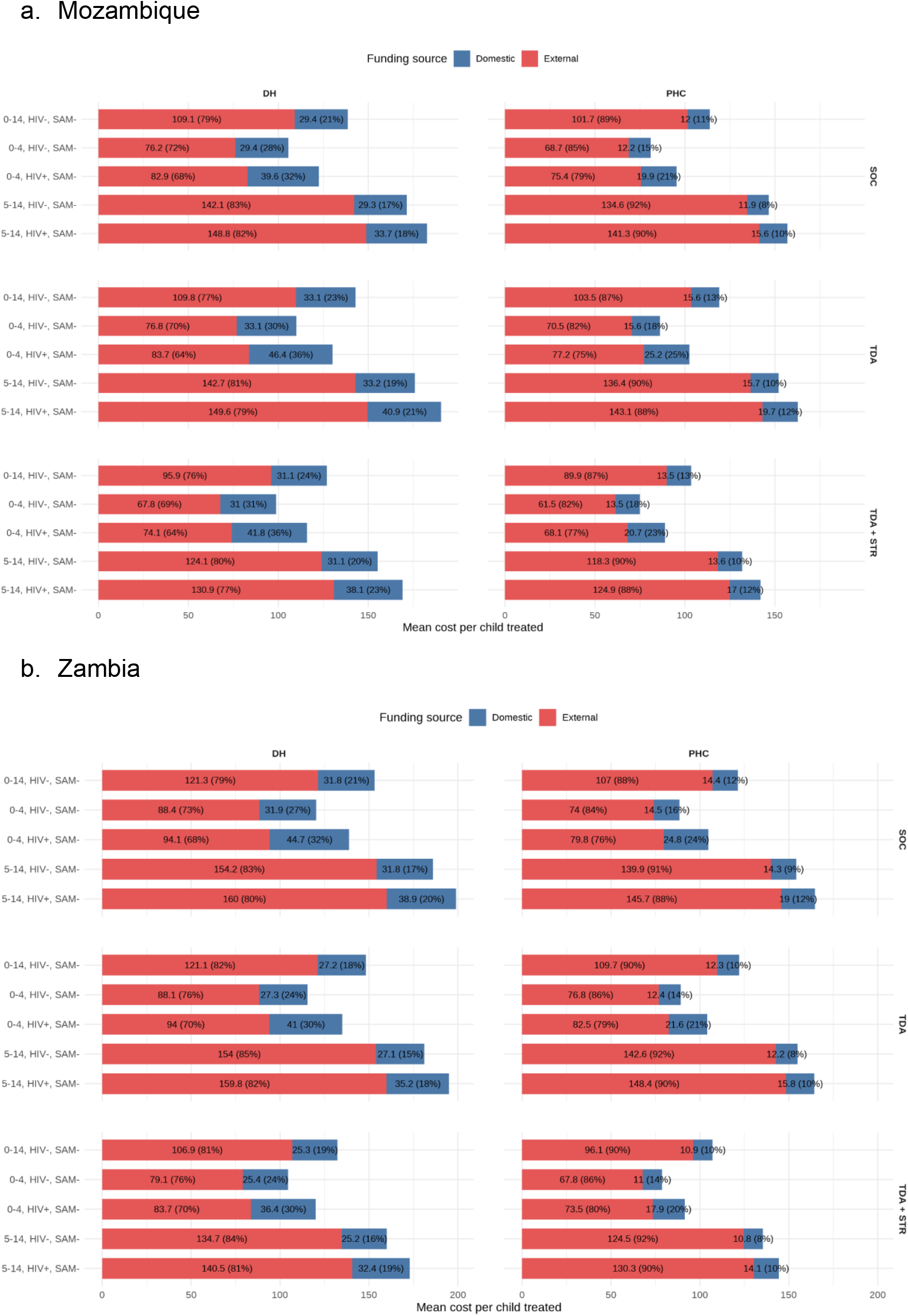
Cost per child treated by age group, HIV status, strategy, funding sources, health care level and country.

**Appendix Table 3.** Per activity economic cost parameters (mean, SD) for children aged 0-14 years (HIV-, SAM-) by health care level, intervention, and country.

|  | Mozambique |  |  |  | Zambia |  |  |  |
|  | SOC |  | TDA+STR |  | SOC |  | TDA+STR |  |
|  | DH | PHC | DH | PHC | DH | PHC | DH | PHC |
|---|---|---|---|---|---|---|---|---|
| Screening for TB | 1.01 (0.00) | 1.02 (0.01) | 0.90 (0.00) | 0.92 (0.02) | 0.67 (0.02) | 0.69 (0.04) | 0.29 (0.03) | 0.32 (0.05) |
| Clinical examination: history, symptoms, physical exam | 1.12 (0.00) | 1.14 (0.01) | 1.58 (0.00) | 1.59 (0.01) | 0.60 (0.03) | 0.64 (0.05) | 0.49 (0.03) | 0.51 (0.04) |
| Clinical examination: vital signs, measurements | 0.47 (0.00) | 0.48 (0.01) | 0.60 (0.00) | 0.62 (0.01) | 0.25 (0.02) | 0.28 (0.05) | 0.23 (0.03) | 0.25 (0.05) |
| Collecting sputum sample | 0.37 (0.04) | 0.60 (0.12) | 0.46 (0.04) | 0.69 (0.12) | 0.59 (0.21) | 0.69 (0.24) | 0.54 (0.09) | 0.66 (0.22) |
| Collecting stool sample | 0.46 (0.04) | 0.69 (0.12) | 0.44 (0.04) | 0.67 (0.12) | 0.67 (0.21) | 0.77 (0.24) | 0.63 (0.09) | 0.75 (0.22) |
| Processing sample (sputum, stool) and conducting Xpert Ultra test | 10.96 (0.64) | 15.42 (5.40) | 12.12 (0.39) | 15.76 (4.44) | 19.37 (2.87) | 21.39 (2.90) | 19.02 (2.93) | 22.27 (4.01) |
| Smear microscopy - all sample types | 7.65 (1.15) | 7.19 (2.57) | 8.86 (1.41) | 8.83 (4.00) | 13.56 (5.23) | 14.97 (5.83) | 11.34 (5.98) | 12.55 (6.89) |
| Conducting digital chest X-ray | 8.03 (5.84) | - | 8.27 (5.76) | 1.68 | 4.88 (1.82) | 9.68 (9.47) | 4.53 (2.52) | 9.78 (9.54) |
| Conducting urine-LAM test* | 9.54 (0.02) | 8.80 (1.06) | 9.88 (0.02) | 9.01 (1.25) | 9.35 (0.43) | 9.07 (0.61) | 7.79 (0.17) | 7.71 (0.87) |
| Conducting abdominal ultrasound* | - | - | 3.38 (0.68) | 2.60 | - | - | 3.24 (1.73) | 7.14 (6.84) |
| Conducting clinical assessment - SOC | 0.34 (0.00) | 0.44 (0.13) | - | - | 0.65 (0.08) | 0.68 (0.07) | - | - |
| Conducting clinical assessment using the TDA-A | - | - | 1.37 (0.01) | 1.37 | - | - | 0.60 (0.03) | 0.61 (0.03) |
| Conducting clinical assessment using the TDA-B | - | - | - | 1.20 (0.91) | - | - | - | 1.31 (0.90) |
| Conducting clinical assessment using the TDA-HIV* | - | - | 0.96 (0.01) | 0.96 | - | - | 0.55 (0.03) | 0.55 (0.03) |
| Diagnosis & Treatment - standard regimen | 108.14 (2.74) | 105.32 (0.85) | 110.53 (2.87) | 108.05 (1.46) | 113.12 (2.55) | 106.36 (2.90) | 111.71 (1.78) | 106.80 (3.66) |
| Diagnosis & Treatment - shortened regimen | - | - | 94.86 (2.87) | 92.37 (1.45) | - | - | 96.28 (1.72) | 91.78 (3.47) |

\*Only conducted in HIV-positive children.
Note: No reported use of TDA-SAM by healthcare workers interviewed in the time and motion study, so we were not able to cost this activity.

**Appendix Table 4.**
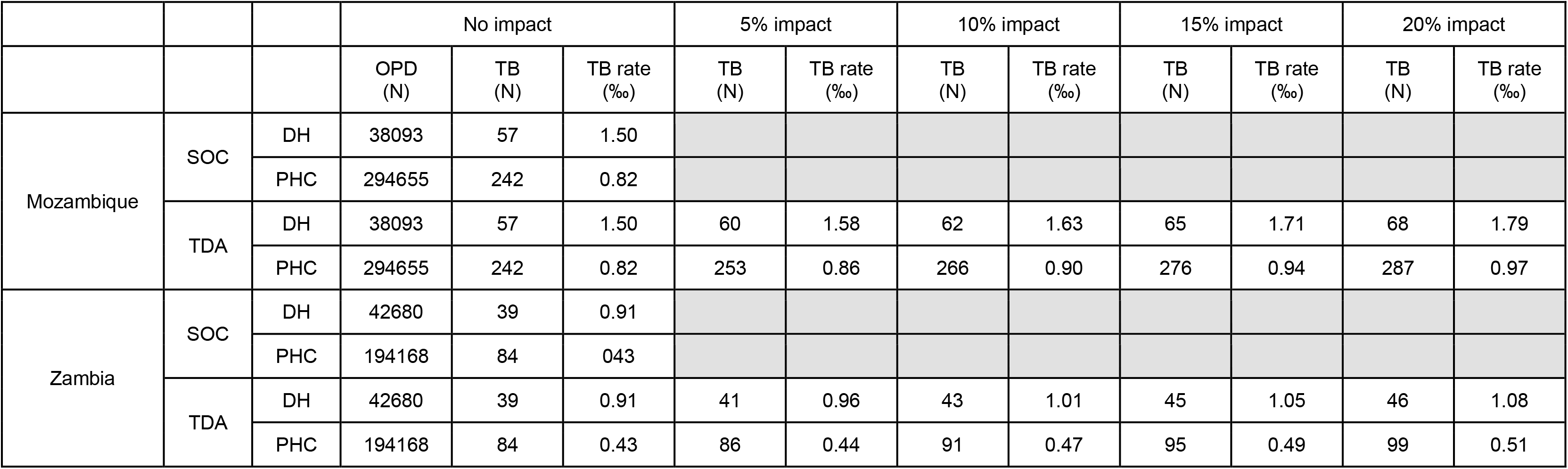
TB notifications and TB rates per 1,000 children attending OPD by impact scenario, health care level, intervention phase and country.

